# Urinary proteomics in the MRI era: External validation of CE-MS-derived biomarkers and risk nomograms for prostate cancer diagnosis

**DOI:** 10.64898/2026.11.30.26369201

**Authors:** Kirubel Nigusu Jobre, Maria Frantzi, Ana Cristina Morillo, Guillermo Lendinez-Cano, Adam Gurwin, Zoran Culig, Antonia Vlahou, Ana Blanca Pedregosa, Antonio Lopez Beltran, José Carlos Bautista Vidal, Laura Chamorro Castillo, Harald Mischak, Enrique Gomez-Gomez, Bartosz Małkiewicz

**Affiliations:** Department of Biomarker Research, Mosaiques Diagnostics GmbH, Hannover, Germany; Wrocław Medical University, Wrocław, Poland; Department of Urology, Reina Sofia University Hospital; Maimonides Institute of Biomedical Research of Cordoba; University of Cordoba, Cordoba, Spain; Department of Urology, Virgen del Rocio University Hospital; IBIS, Seville, Spain; Department of Minimally Invasive and Robotic Urology, Centre of Excellence in Urology, Wrocław Medical University, Wrocław, Poland; Experimental Urology, Department of Urology, Medical University of Innsbruck, Innsbruck, Austria; Systems Biology Center, Biomedical Research Foundation of the Academy of Athens, Athens, Greece; Department of Morphological Sciences, Cordoba University, Cordoba, Spain; Institute of Cardiovascular and Medical Sciences, University of Glasgow, Glasgow, United Kingdom; Department of Urology, Carlos Haya Regional Hospital, Málaga, Spain

**Keywords:** Biomarkers, External validation, Magnetic resonance imaging, Prostate cancer, Proteomics, Urine

## Abstract

**Background and Objective:** Urinary proteomic biomarkers may complement magnetic resonance imaging (MRI) in prostate cancer (PCa) diagnosis. We externally validated the established proteomics 181-BM classifier, proteomics-derived locked nomograms, and assessed recalibration and MRI integration.

**Methods:** We analysed 262 biopsy-naive men within two previously published contemporary MRI-guided PCa cohorts. Outcomes were any PCa and clinically significant PCa (csPCa; ISUP grade group≥2). Nomograms combining proteomics-derived 181-BM, 19-BM, PSA density, and age, developed in a historical PCa cohort, were externally validated. Intercept recalibration and MRI-model development were internally validated using 2,000 bootstrap resamples. Exploratory biopsy-deferral thresholds ranged from 5-20%.

**Key Findings and Limitations:** Any PCa and csPCa occurred in 213/262 (81.3%) and 130/262 (49.6%) patients within the contemporary MRI-guided PCa cohorts. At the prespecified 0.007 cutoff, 181-BM sensitivity was 72% and specificity 69% for any PCa (AUC=0.78). Locked nomogram AUCs were 0.87 (95% CI 0.82–0.92) and 0.85 (0.80–0.90) for any PCa and csPCa, respectively. Mean predicted risks were 42% and 21.6%, with calibration intercepts of 2.56 and 2.00. Dual-biomarker MRI models had bootstrap optimism-corrected AUCs of 0.92 and 0.86, respectively. The nomogram intercepts were recalibrated and the MRI models were developed and evaluated in the same cohort; low-PI-RADS subgroups were small.

**Conclusions and Clinical Implications:** The 181-BM model retained discrimination for any PCa in this contemporary MRI-selected population. The locked nomograms also maintained strong discrimination. MRI integration suggested additional diagnostic value but needs to be externally validated.

**Patient Summary:** Urine-based proteomics biomarkers helped identify men at higher risk of PCa. Combining them with MRI showed value in this exploratory setting.

**Advancing Practice: What does the study add?:** 181-BM proteomics classifier and dual-biomarker nomograms were externally validated in two contemporary MRI-guided cohorts. Intercept calibration and MRI integration were assessed with bootstrap internal validation to assess absolute risk. These analyses identify promising approaches in the context of improving risk assessment for PCa at the diagnostic setting.

## Introduction

Prostate cancer (PCa) represents a substantial and increasing global health burden^1,2^. Contemporary diagnostic pathways aim to detect clinically significant PCa (csPCa), while minimizing unnecessary biopsies and overdiagnosis^3^. Current European guidelines integrate magnetic resonance imaging (MRI) and prostate-specific antigen density (PSAD) into biopsy decision-making^4^ while AUA/SUO guidelines recommend individualized risk assessment^5^ and selective use of biomarkers when results could influence biopsy decisions^6^. Biopsy complications^7^ and overdiagnosis^8^ underscore the need for more precise diagnostic strategies.

Although MRI has transformed PCa diagnosis, a negative result does not fully exclude csPCa^9^, while targeted biopsy alone can miss cancers detected by combined sampling^10^. Complementary molecular information may therefore improve risk stratification within MRI-based pathways.

Urinary biomarkers offer a noninvasive complement to established diagnostic tools. RNA-based assays include ExoDx Prostate Intelliscore^11^, MyProstateScore 2.0^12^ and SelectMDx^13^, with a systematic review addressing their value in low/equivocal MRI settings (PI-RADS 1–3)^14^. A single urinary capillary electrophoresis-mass spectrometry (CE-MS) profile can generate scores for two previously developed proteomic/peptidomic-based classifiers: 181-BM for any PCa^15^ and 19-BM for csPCa^16^. Previous studies developed 19-BM-based clinical nomograms^16,17^ and both cohorts that are included in the present study, together with their 19-BM results, have already been published^18,19^.

Here, we aimed to externally validate unchanged 181-BM and locked proteomics-based dual-biomarker nomograms in contemporary MRI-based cohorts, but also assess intercept recalibration, and separately investigate MRI integration. Secondary analyses examined MRI strata, hypothetical biopsy deferrals, and differences between centres.

## Patients and methods

### Study design and cohorts

Previously collected CE-MS datasets evaluated within the ONCOVER cohort were used for the dual-biomarker model development, while two contemporary MRI-guided cohorts from FIS project PI22/01769 provided external validation data. Reporting follows STARD 2015 (**Supplementary Material 1**)^20^ and TRIPOD principles, with the accompanying TRIPOD+AI reporting checklist^21^ provided in **Supplementary Material 2**.

ONCOVER cohort comprised 823 biopsy-naive and previously biopsied men referred for transrectal ultrasound-guided biopsy at Reina Sofía University Hospital, Córdoba, during January 2013-July 2015, with PSA<15 ng/mL and no previous PCa diagnosis^15,16^. Urine was collected before biopsy without prostate massage, under approved Protocol 30/1992 and informed consent, as also reported in the original 181-BM publication^15^. The ONCOVER cohort was the development cohort for both classifiers: 19-BM employing 543 patients for training^16^, while 181-BM employing 413, respectively^15^.

FIS cohort included patients attending Reina Sofía University Hospital, Córdoba, and Virgen del Rocío University Hospital (IBIS), Seville, including 101 men prospectively monitored during June 2021–July 2022 and retrospectively selected for analysis^18^, and a second cohort of 161 patients prospectively recruited during January 2022–March 2025, used for prospective validation^19^. Both cohorts and their 19-BM validation results were previously published^18,19^. Participants were biopsy-naive, and the cohorts did not overlap. Both studies received approval by the Reina Sofía Hospital Research Ethics Committee (Córdoba, Spain), and participants provided written informed consent; the prospective study reported approval no. 340, reference 5454^18,19^. **Figure 1** distinguishes the analysis groups based on the available clinical records. Previously published studies using these cohorts reported recruitment and biopsy protocols^18,19^. Biopsy referral was based on clinical suspicion, PSA-related criteria, and, in the prospective cohort, ERSPC3/4 risk assessment and MRI/PSA/PSAD criteria. Urine was collected 30–60 minutes before biopsy without preceding prostate massage or DRE. Biopsy histopathology served as the reference standard, with urinary proteomic scoring and histopathological assessment performed independently and blinded to each other’s results. Detailed recruitment criteria and sampling procedures are reported in **Supplementary Material 3**.

**Figure 1.**
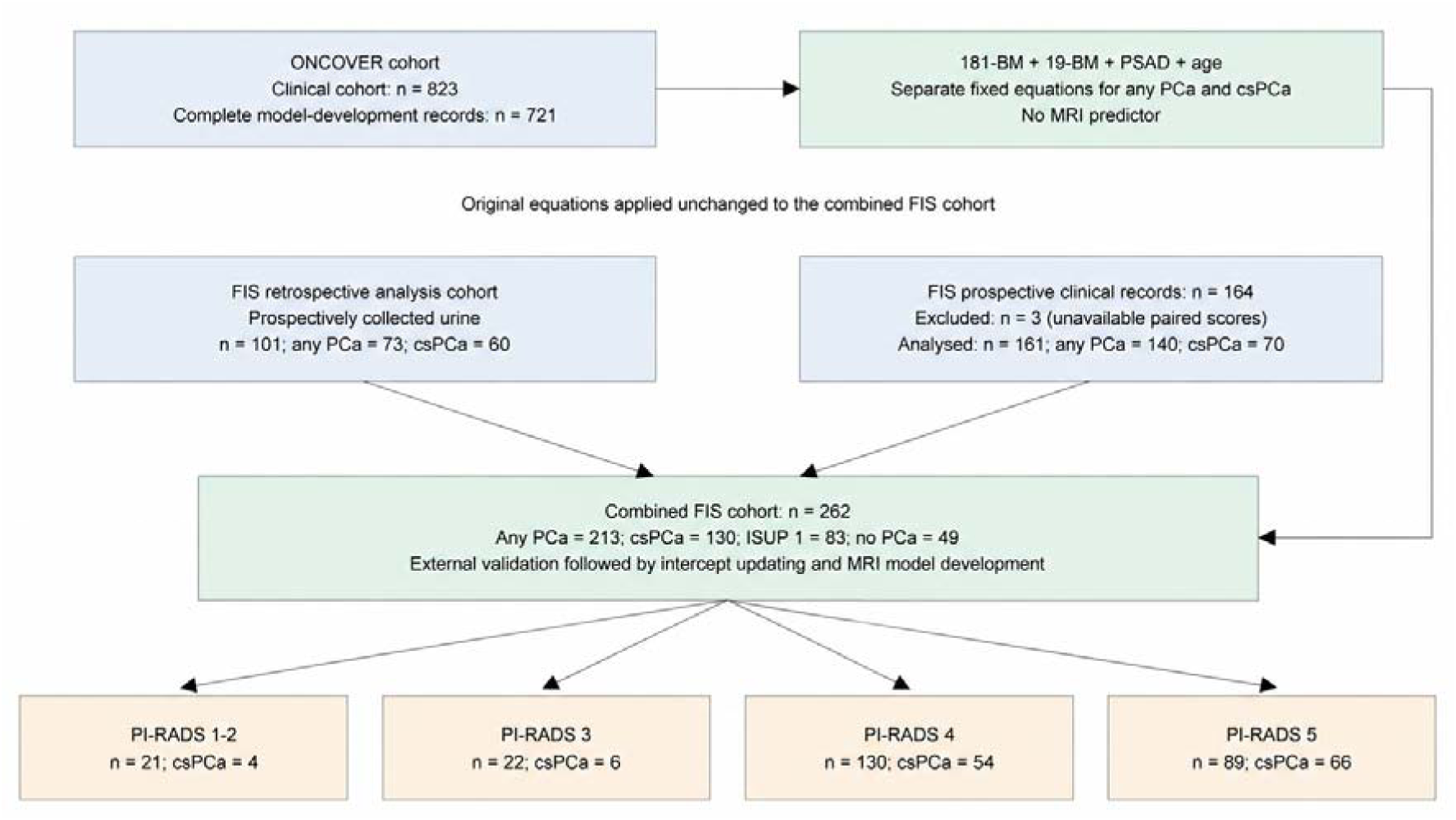
Study cohorts and model development, external validation and recalibration. ONCOVER comprised 823 clinical participants; 721 complete records were used for dual-biomarker model development. FIS included 101 retrospectively analysed patients and 164 prospective clinical records, of which three lacked paired urinary scores, leaving 161 for analysis. Fixed equations were evaluated first; intercept updating and MRI-model development then used the same 262 FIS patients.

### Urinary proteomic biomarker models and clinical predictors

Previously developed support vector machine classifiers applied unchanged, with generated 181-BM and 19-BM scores both derived from one standardized CE-MS profile^15,16^. Published score cutoffs were prespecified: 0.007 for 181-BM and −0.07 for 19-BM. Age, PSAD, and biomarker scores were continuous, while PI-RADS was treated as an ordinal score (1–5). Predictor selection followed clinical assessment^4^ and previous proteomic nomograms^17^. Probability-threshold and Youden analyses were post hoc.

### Study outcomes

The primary endpoint was biopsy-detected PCa, while csPCa (ISUP grade group ≥2) was the clinically prioritized secondary endpoint. Both urinary scores and binary outcomes were complete in all 262 FIS participants. Biopsy histopathology served as the diagnostic reference standard.

### Statistical analysis

Continuous variables are summarized as median (Q1–Q3), and categorical variables as n (%). AUCs have DeLong 95% confidence intervals (CIs); Sensitivity, specificity, PPV and NPV were reported with exact Clopper–Pearson 95% CIs, which do not account for uncertainty from model fitting or recalibration. The prospective cohort size for 181-BM followed the expected AUCs of 0.81 for 181-BM versus 0.69 for PSAD, 80% power, two-sided α=0.05, and csPCa prevalence ≥30%, requiring 161 evaluable patients^19^. This sample-size calculation was not designed for the secondary subgroup analyses or MRI-model development.

### External validation and recalibration of nomograms

The ONCOVER cohort comprised 823 patients, with 721 complete records informing the dual-biomarker development analysis. Separate logistic equations predicted any PCa and csPCa using 181-BM, 19-BM, PSAD, and age, without MRI. The fixed equations were applied unchanged to FIS and compared with the urinary scores alone, PSA, PSAD, PI-RADS, and ERSPC. AUCs were compared with the locked nomograms using paired DeLong tests on identical patients. Calibration was evaluated by comparing predicted cancer probabilities with observed biopsy outcomes, using overall predicted and observed cancer rates, the calibration intercept and slope, and grouped calibration plots. The intercept of each nomogram was then recalibrated using FIS data, while all original predictor coefficients remained unchanged. Recalibration was repeated in 2,000 patient-level bootstrap samples to estimate uncertainty and adjust performance estimates for optimism. The original nomogram equations and recalibrated intercepts are provided in **Supplementary Material 3**.

### Exploratory MRI integration

Separate logistic regression models were evaluated in FIS cohorts, including MRI (PI-RADS) alone, MRI+PSAD, and MRI+PSAD+age, with each model further extended by the inclusion of 181-BM, 19-BM, or both. Nested models were compared using likelihood-ratio (LR) tests. We also fitted 19-BM+MRI with and without 181-BM. All MRI-model coefficients were refitted in each bootstrap resample to estimate optimism-corrected AUCs and net benefit. Paired DeLong tests were reserved for comparisons with fixed scores; unpaired tests compared centre AUCs. MRI-model development and intercept recalibration used FIS cohort and were assessed using bootstrap internal validation.

### Clinical utility and subgroup analyses

Decision curves compared the intercept-recalibrated csPCa nomogram and FIS-developed MRI models under biopsy-all and biopsy-none assumptions^22,23^ using predicted csPCa-risk thresholds of 5%–20%. All probability-based biopsy consequences used recalibrated nomogram probabilities or newly fitted MRI probabilities, applied without subgroup refitting **(Supplementary Tables S1–S3)**. Deferral meant risk below the threshold. Bootstrap optimism correction was applied to net benefit, but hypothetical biopsy-deferral and missed-cancer counts were calculated in the same cohort without optimism correction. Weighted net biopsies avoided were estimated by balancing unnecessary biopsies avoided against the risk of csPCa missed, and therefore represent a measure of net clinical benefit rather than actual biopsy-deferral counts. Subgroup analyses according to MRI findings, comparisons across participating centres and biomarker-score tertiles were considered exploratory. No statistical imputation or multiplicity adjustment was applied. Analyses used R 4.6.1 and two-sided P<0.05.

## Results

### External clinical validation of the 181-BM model for detection of any PCa

Among 262 men, biopsy detected any PCa in 213 (81.3%) and csPCa in 130 (49.6%). Corresponding rates were 72.3% and 59.4% in the retrospective cohort, compared with 87% and 43.5% in the prospective cohort. 219/262 (83.6%) had PI-RADS 4–5 (**Table 1**). At the published 181-BM cutoff of 0.007^15^, sensitivity and specificity were 0.72 and 0.69 for any PCa and 0.78 and 0.49 for csPCa, respectively. For any PCa, 187/262 patients (71.4%) were correctly classified. The AUC was 0.78 (95% CI 0.71–0.86) for any PCa and 0.69 (0.62– 0.75) for csPCa (**Table 2**). The post hoc Youden-selected 181-BM cutoff of −0.190 yielded sensitivity of 0.84 (179/213) and specificity of 0.67 (33/49) for any PCa in the same cohort used to select the cutoff. Comparative ROC curves for any PCa are shown by cohort (**Figure 2A–B**). Cohort-specific results are in **Supplementary Table S4**. In PI-RADS 1–3, the 181-BM AUC for any PCa was 0.77 (0.62–0.92; **Supplementary Table S5**).

**Figure 2.**
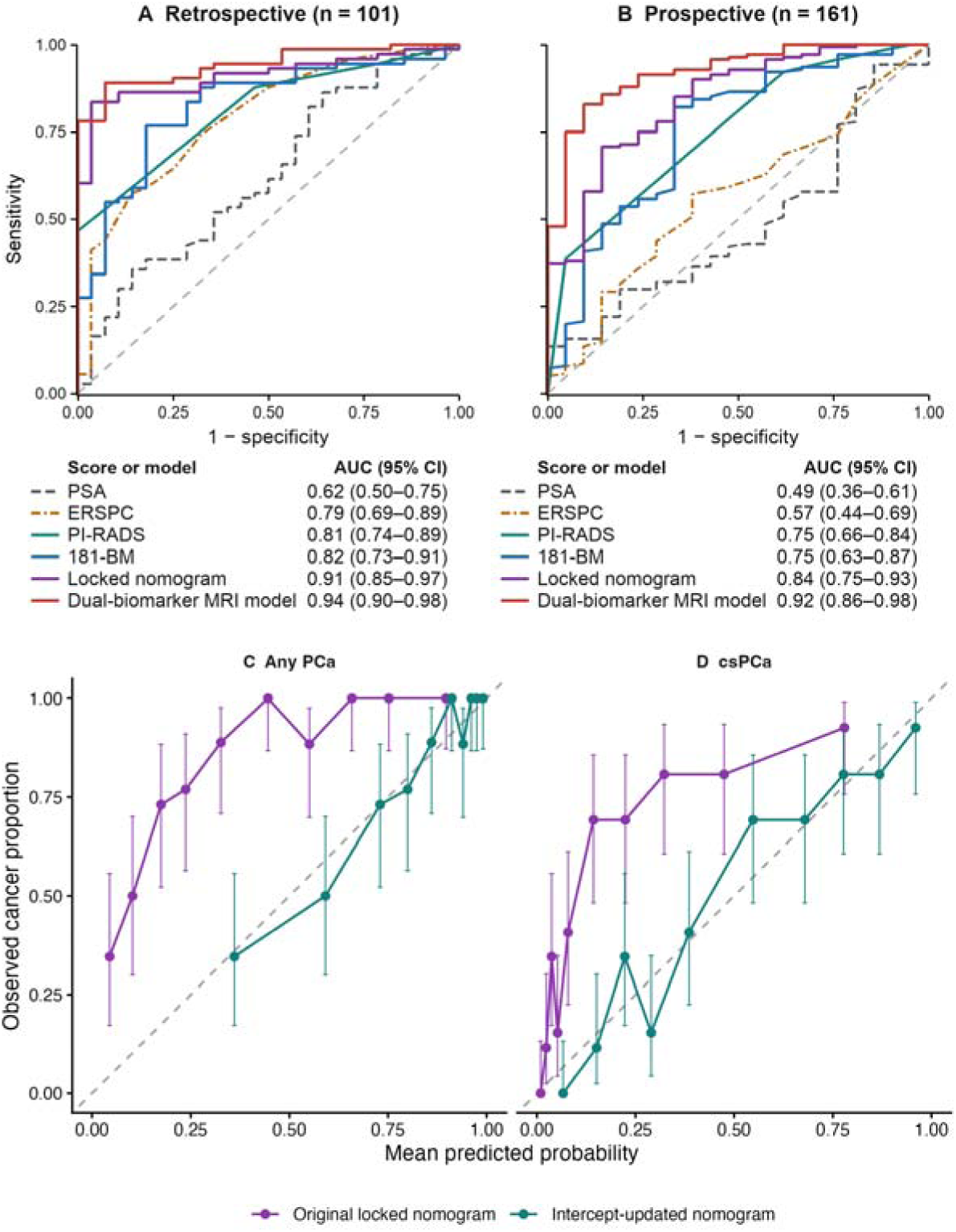
Discrimination and calibration in FIS. A–B: ROC curves for any PCa in the same patients within each cohort (A: retrospective, n = 101; B: prospective, n = 161). AUCs have DeLong 95% CIs. The locked nomogram combines both biomarkers, PSAD and age. The MRI model adds PI-RADS. C–D: observed cancer proportions against mean predicted probabilities in ten equal-count groups for the original locked and intercept-updated nomograms. Vertical intervals are exact binomial 95% CIs; the dashed diagonal represents ideal calibration. Intercept recalibration used FIS outcomes.

**Table 1.** Clinical characteristics in the combined, retrospective, and prospective cohorts.

| **Characteristic** | **Combined (n=262)** | **Retrospective analysis (n=101)** | **Prospective (n=161)** |
|---|---|---|---|
| Patients, n | 262 | 101 | 161 |
| Age, years, median (Q1–Q3) | 65 (60–70) | 65 (59–71) | 65 (61–70) |
| PSA, ng/mL, median (Q1–Q3) | 6.31 (4.96–8.14) | 6 (4.52–7.49) | 6.31 (5.22–8.3) |
| Prostate volume, mL, median (Q1–Q3) | 42.84 (32–58) | 46 (36–66) | 41 (30–54) |
| PSAD, ng/mL/cm<sup>3</sup>, median (Q1–Q3) | 0.149 (0.102–0.201) | 0.125 (0.082–0.183) | 0.165 (0.114–0.212) |
| PSAD <0.15 ng/mL/cm<sup>3</sup>, n (%) | 133 (50.8%) | 64 (63.4%) | 69 (42.9%) |
| PSAD ≥0.15 ng/mL/cm<sup>3</sup>, n (%) | 129 (49.2%) | 37 (36.6%) | 92 (57.1%) |
| Digital rectal examination (DRE), n (%) |  |  |  |
| Normal | 203 (77.5%) | 78 (77.2%) | 125 (77.6%) |
| Pathological | 53 (20.2%) | 18 (17.8%) | 35 (21.7%) |
| Not performed / no result | 6 (2.3%) | 5 (5%) | 1 (0.6%) |
| Family history, n (%) |  |  |  |
| No | 220 (84%) | 86 (85.1%) | 134 (83.2%) |
| Yes | 42 (16%) | 15 (14.9%) | 27 (16.8%) |
| Type of biopsy, n (%) |  |  |  |
| Systematic | 29 (11.1%) | 14 (13.9%) | 15 (9.3%) |
| Targeted | 7 (2.7%) | 5 (5%) | 2 (1.2%) |
| Combined | 223 (85.1%) | 79 (78.2%) | 144 (89.4%) |
| N/A | 3 (1.1%) | 3 (3%) | 0 (0%) |
| PI-RADS category, n (%) |  |  |  |
| PI-RADS 1 | 1 (0.4%) | 0 (0%) | 1 (0.6%) |
| PI-RADS 2 | 20 (7.6%) | 10 (9.9%) | 10 (6.2%) |
| PI-RADS 3 | 22 (8.4%) | 14 (13.9%) | 8 (5%) |
| PI-RADS 4 | 130 (49.6%) | 43 (42.6%) | 87 (54%) |
| PI-RADS 5 | 89 (34%) | 34 (33.7%) | 55 (34.2%) |
| Biopsy outcome, n (%) |  |  |  |
| No PCa | 49 (18.7%) | 28 (27.7%) | 21 (13%) |
| ISUP grade group 1 | 83 (31.7%) | 13 (12.9%) | 70 (43.5%) |
| ISUP grade group 2 | 65 (24.8%) | 25 (24.8%) | 40 (24.8%) |
| ISUP grade group 3 | 46 (17.6%) | 25 (24.8%) | 21 (13%) |
| ISUP grade group 4 | 13 (5%) | 6 (5.9%) | 7 (4.3%) |
| ISUP grade group 5 | 6 (2.3%) | 4 (4%) | 2 (1.2%) |
| Any PCa, n (%) | 213 (81.3%) | 73 (72.3%) | 140 (87%) |
| csPCa (ISUP grade group ≥2), n (%) | 130 (49.6%) | 60 (59.4%) | 70 (43.5%) |

Continuous variables are median (Q1–Q3). Percentages use the full cohort denominator. Biomarker scores, age, PSA, prostate volume, PSAD, PI-RADS and binary outcomes were complete. N/A indicates unavailable information.

**Table 2.** Validation of unchanged 181-BM in the combined FIS cohort (n=262).

| **Endpoint** | **n/events** | **AUC (95% CI)** | **Sensitivity** | **Specificity** | **PPV** | **NPV** | **TP/FP/TN/FN** |
|---|---|---|---|---|---|---|---|
| Any PCa | 262/213 | 0.78 (0.71–0.86) | 0.72 (0.65–0.78) | 0.69 (0.55–0.82) | 0.91 (0.86–0.95) | 0.36 (0.27–0.47) | 153/15/34/60 |
| csPCa | 262/130 | 0.69 (0.62–0.75) | 0.78 (0.70–0.85) | 0.49 (0.40–0.58) | 0.60 (0.52–0.68) | 0.69 (0.59–0.78) | 101/67/65/29 |

The unchanged 181-BM score is evaluated against both endpoints at 0.007. AUCs have DeLong 95% CIs; sensitivity, specificity, PPV and NPV have exact Clopper–Pearson 95% CIs. TP/FP/TN/FN denotes true positives/false positives/true negatives/false negatives. Cohort-specific estimates are in **Supplementary Table S4**.

### Validation and recalibration of dual-biomarker nomograms

The locked nomograms yielded AUCs of 0.87 (95% CI 0.82–0.92) for any PCa and 0.85 (0.80–0.90) for csPCa, versus 0.58 and 0.54 for PSA (both P<0.001), 0.70 and 0.61 for PSAD (both P<0.001) and 0.79 and 0.70 for PI-RADS (P=0.042 and P<0.001, respectively; **Figure 3**). Combined-cohort ERSPC AUCs were 0.72 (95% CI 0.63–0.80) for any PCa and 0.63 (0.56–0.70) for csPCa (both P<0.001). Mean predicted risks were 42% for any PCa and 21.6% for csPCa, versus observed prevalences of 81.3% and 49.6%, respectively. Calibration intercepts were 2.56 (bootstrap 95% CI 2.23–2.93) and 2.00 (1.69–2.30), with slopes of 1.18 and 1.01. Intercept recalibration aligned average predictions with observed prevalences by construction, without changing AUCs (**Figure 2C–D**). Córdoba and Seville centres’ locked AUCs did not differ significantly, 0.89 and 0.85 for any PCa (P=0.511) and 0.89 and 0.84 for csPCa (P=0.316; **Supplementary Table S6**).

**Figure 3.**
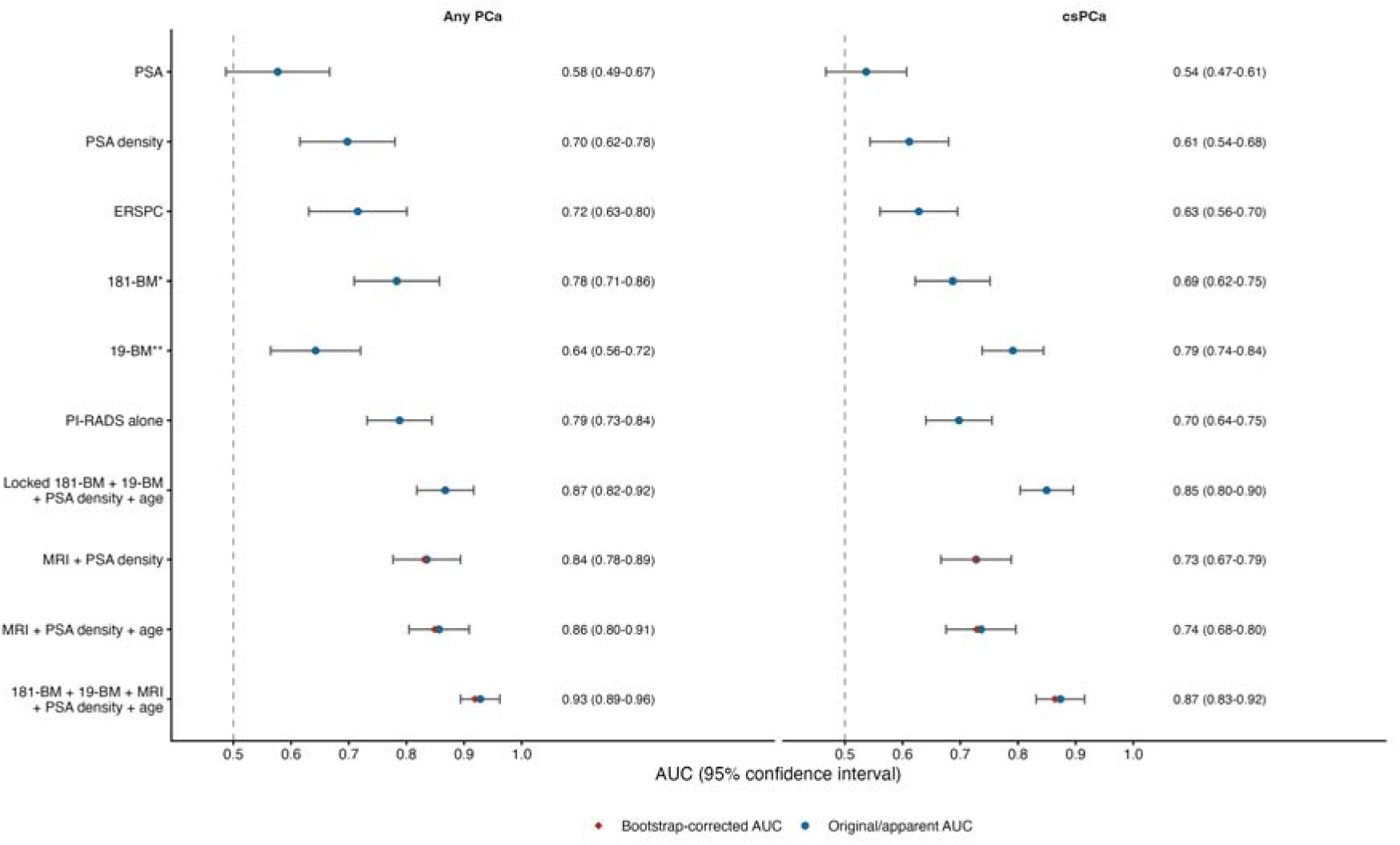
**Diagnostic performance of urinary biomarkers, clinical comparators and integrated** models in FIS (n=262). Separate panels show any PCa and csPCa. Blue points and horizontal bars show original/apparent AUCs and DeLong 95% CIs. Red diamonds show bootstrap optimism-corrected AUCs for FIS-developed MRI models; confidence intervals are not shown for the bootstrap optimism-corrected AUCs. The locked 181-BM+19-BM+PSA density+age equations were applied unchanged; intercept recalibration leaves AUCs unchanged. PI-RADS alone is evaluated as an ordinal score. MRI+PSAD and the other MRI-integrated models were fitted in FIS. *181-BM was originally developed to detect any PCa. **19-BM was originally developed to detect csPCa (ISUP grade group ≥2).

### Additional MRI integration

Apparent AUCs for any PCa and csPCa, respectively, were 0.84 and 0.73 for MRI+PSAD, 0.86 and 0.74 for MRI+PSAD+age, and 0.93 and 0.87 for the proteomics-derived (181-BM/19-BM) dual-biomarker MRI model. The dual-biomarker MRI model had bootstrap optimism-corrected AUCs of 0.92 for any PCa and 0.86 for csPCa **(Figure 3)**. Adding 181-BM to 19-BM+MRI+PSAD+age improved model fit for both endpoints (both LR P < 0.001). For newly fitted models without PSAD or age, adding 181-BM to 19-BM+MRI improved model fit for csPCa (LR P=0.00032), with the apparent AUC increasing from 0.85 to 0.86 (**Supplementary Table S7**).

### MRI-stratified diagnostic performance and clinical utility

Among 43 PI-RADS 1–3 patients, locked-model AUCs were 0.87 for any PCa and 0.81 for csPCa, respectively **(Supplementary Table S8).** Using intercept-recalibrated csPCa risks, increasing the threshold from 5% to 20% increased biopsy deferrals from 1/43 to 12/43 and missed csPCa from 0/10 to 1/10 (**Supplementary Table S2; Supplementary Figure S1).** In PI-RADS 4, the dual-biomarker MRI model would defer 35/130 biopsies at 20% threshold at the cost of 1/54 csPCa (**Supplementary Table S3**). **Figure 4** shows bootstrap optimism-corrected full-cohort decision curves. Additional subgroup and complementarity analyses appear in **Supplementary Figures S2–S4.**

**Figure 4.**
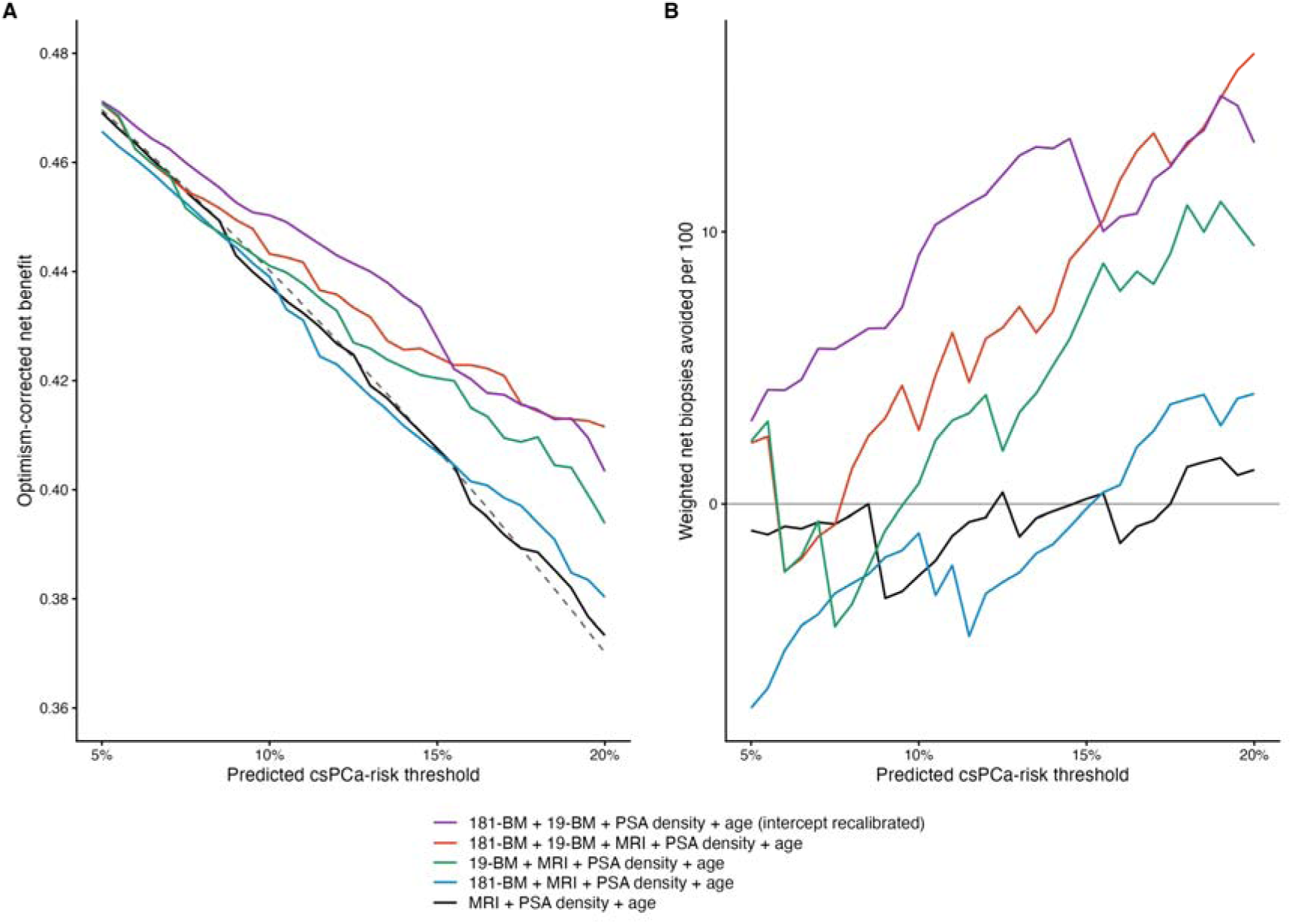
Internally assessed clinical utility in all 262 FIS participants. A: bootstrap optimism-corrected decision curves over 5%–20% predicted csPCa risk; dashed line, biopsy-all; horizontal zero, biopsy-none. B: weighted net biopsies avoided per 100 relative to biopsy-all, calculated as 100 × (bootstrap optimism-corrected model net benefit − biopsy-all net benefit) / [threshold / (1 − threshold)]. The dual-biomarker nomogram is intercept-recalibrated in FIS, with original slopes fixed. MRI models were developed in FIS. Intercept recalibration and MRI-model fitting were repeated in 2,000 bootstrap samples drawn from the FIS cohort. Weighted values are not actual deferral counts.

## Discussion

This study provides external validation of both the 181-BM urinary proteomic classifier and proteomics-derived locked dual-biomarker nomograms in contemporary MRI-based diagnostic cohorts. Three principal findings emerge. First, at its published cutoff, 181-BM showed 72% sensitivity and 69% specificity for any PCa. Second, locked nomograms integrating 181-BM, 19-BM, PSA density (PSAD), and age demonstrated strong discrimination for both any PCa and csPCa, outperforming PSA, PSAD, ERSPC, and individual urinary biomarkers. Third, exploratory integration of 181-BM and 19-BM with MRI improved apparent discrimination, suggesting complementary diagnostic value.

At the published cutoff, sensitivity for any PCa was lower than originally reported (0.72 versus 0.93), while specificity was similar after rounding (0.69)^15^. The 181-BM AUC was 0.78 for any PCa, comparable to the originally reported 0.81, despite markedly different disease prevalences (81.3% versus 33.7%)^15^. These findings suggest that discrimination was largely preserved, although operating characteristics differed in the contemporary MRI-selected population. Interobserver variation at the ISUP 1/2 boundary has been reported^24^ but was not measured here.

The classifiers target different endpoints: any PCa for 181-BM and csPCa for 19-BM^15,16^. The original 181-BM report identified 80 sequenced peptides from 33 parent proteins, with prominent collagen fragments^15^. In addition, 14 of 17 sequenced 19-BM peptides were collagen-derived^16^. These findings suggest an association with extracellular-matrix remodeling, although the underlying causal relationships remain to be fully elucidated. Despite their shared biological characteristics, the classifiers target different clinical contexts (**Supplementary Figure S4A**) and are therefore expected to provide complementary diagnostic information, as further explored in the analysis of their published scores (**Supplementary Figure S4B**).

Beyond diagnostic discrimination, these findings highlight the potential clinical utility of urinary biomarker-based risk stratification in guiding biopsy decisions, particularly when integrated with MRI. In patients with PI-RADS 1–3, the locked models maintained good discriminatory performance, while recalibration enabled more clinically meaningful risk estimation. At a 20% risk threshold, approximately 28% of biopsies could potentially be avoided, at the expense of missing one of ten csPCa cases. In PI-RADS 4 patients, 35 of 130 biopsies (26.9%) would have been deferred at a 20% threshold by the dual-biomarker MRI model, missing one of 54 csPCa cases. As the trade-off between biopsy reduction and missed csPCa is threshold-dependent, considering also the limited number of csPCa cases in the PI-RADS 1–3 subgroup, independent external validation could confirm clinical utility and establish appropriate risk thresholds before clinical implementation. Results from other urine tests provide context, but differences between studies prevent direct comparisons of diagnostic performance. ExoDx reported AUC 0.70 in 1,212 initial-biopsy patients^11^; MPS2 reported AUC 0.81 in 743 men^12^; SelectMDx reported AUC 0.75 when combined with MRI in 163 biopsy-naive prospectively studied patients^13^. Differences in populations, assays, and modelling preclude superiority claims.

The strengths of our study include evaluation of 181-BM at its prespecified cutoff, unchanged application of the urinary scores and locked nomogram coefficients, independent external evaluation for both diagnostic endpoints, and urine collection without prostate massage. Evaluation within contemporary MRI-based pathways directly addresses a potential complementary role for these tests. Both scores can be obtained from one CE-MS profile.

Both urinary classifiers were trained using ONCOVER participants, so the nomogram coefficients were estimated in part from in-sample classifier scores. The prevalence of csPCa was 63.4% (92/145) in Córdoba and 32.5% (38/117) in Seville. Limitations include recruitment, biopsy sampling, local pathology, and centre case-mix differences. Biopsy is an imperfect reference standard. Generalisability would benefit from broader representation of lower PI-RADS categories. The nomogram intercepts and MRI models were fitted and evaluated in the same patients, so their performance estimates may be optimistic. Assessing their additional benefit requires independent validation.

### Conclusions

181-BM and the locked dual-biomarker nomograms retained discrimination in an external MRI-selected cohort, but the absolute risks predicted by the nomograms required recalibration. Risk recalibration and integration with MRI findings further highlighted their potential to improve individualized prostate cancer risk assessment and refine biopsy decision-making. These findings support the clinical promise of combining urinary biomarkers with MRI, while emphasizing the need for independent validation of associated risk thresholds to support clinical implementation.

## Declarations

### Ethics approval and consent to participate

ONCOVER ethics approval and informed consent were reported under Reina Sofía Hospital protocol 30/1992^15^. Both FIS studies reported approval by the Reina Sofía Hospital Research Ethics Committee (Córdoba, Spain) and written informed consent ^18,19^. The retrospective cohort report lists PI22/01769; the prospective report also specifies approval no. 340, reference 5454.

### Author contributions

Kirubel Nigusu Jobre, Maria Frantzi, Enrique Gomez-Gomez, and Bartosz Małkiewicz conceived and designed the study. Maria Frantzi, Ana Cristina Morillo, Guillermo Lendinez-Cano, Laura Chamorro Castillo, Ana Blanca Pedregosa, Antonio Lopez Beltran, José Carlos Bautista and Enrique Gomez-Gomez contributed to clinical data acquisition, sample analysis, or data curation. Maria Frantzi and Kirubel Nigusu Jobre performed the statistical analyses. Adam Gurwin, Zoran Culig, Ana Blanca Pedregosa, Antonio Lopez Beltran, Antonia Vlahou, Harald Mischak, Enrique Gomez-Gomez, and Bartosz Małkiewicz contributed supervision and critical revision. Kirubel Nigusu Jobre drafted the manuscript. All authors approved the final version of the manuscript.

### Data access

Enrique Gomez-Gomez and Bartosz Małkiewicz had full access to the complete study data and take responsibility for data integrity and the accuracy of the analyses.

### Data and code availability

De-identified participant-level data from the ONCOVER and FIS cohorts may be made available upon reasonable request to the corresponding author, subject to approval by the relevant data custodians, applicable ethical and institutional requirements, and appropriate data-sharing agreements. The R scripts used for the statistical analyses are available from the corresponding author upon reasonable request.

### Declaration of generative AI use

OpenAI ChatGPT was used to assist with language editing, development and revision of statistical analysis code. The authors reviewed and verified the analyses and figures and take full responsibility for the accuracy, integrity and interpretation of the published work.

## Supporting information

Take-Home Message

