## Supplementary Material 1 for "Urinary proteomics in the MRI era: External validation of CE-MS-derived biomarkers and risk nomograms for prostate cancer diagnosis"

STARD 2015 checklist

| Item | Official STARD 2015 item | Manuscript location and status |
| --- | --- | --- |
| 1 | Identification as a study of diagnostic accuracy using at least one measure of accuracy (such as sensitivity, specificity, predictive values, or AUC) | Title and Abstract: external validation of urinary biomarkers and prediction models; diagnostic AUCs and calibration are reported. |
| 2 | Structured summary of study design, methods, results, and conclusions (for specific guidance, see STARD for Abstracts) | Abstract: Background and Objective; Methods; Key Findings and Limitations; Conclusions and Clinical Implications; Patient Summary. |
| 3 | Scientific and clinical background, including the intended use and clinical role of the index test | Introduction: scientific and clinical background, including the intended use of 181-BM for detection of any PCa and its potential role within contemporary MRI-guided diagnostic pathways. |
| 4 | Study objectives and hypotheses | Introduction, final paragraph: external validation, intercept recalibration, separate MRI integration, MRI strata, biopsy consequences and centre comparisons. |
| 5 | Whether data collection was planned before the index test and reference standard were performed (prospective study) or after (retrospective study) | Patients and methods, Study design and cohorts: ONCOVER development; prospective urine banking followed by retrospective selection of 101 FIS patients; separately recruited prospective cohort of 161. Original validation precedes FIS model updating and MRI development. |
| 6 | Eligibility criteria | Patients and methods - Study design and cohorts; Supplementary Methods (Supplementary material 3): cohort-specific eligibility, biopsy referral, PSA thresholds, ERSPC assessment, MRI findings and PSAD criteria. |
| 7 | On what basis potentially eligible participants were identified (such as symptoms, results from previous tests, inclusion in registry) | Patients and methods - Study design and cohorts; Supplementary Methods (Supplementary material 3): clinical suspicion and PSA, DRE, ERSPC, MRI and PSAD assessment. |
| 8 | Where and when potentially eligible participants were identified (setting, location, and dates) | Patients and methods, Study design and cohorts: ONCOVER, Reina Sofia University Hospital, Cordoba, January 2013-July 2015; FIS, Cordoba and Seville. The earlier FIS cohort used prospectively banked urine from June 2021-July 2022 with retrospective selection; the second cohort was recruited prospectively during January 2022-March 2025. |
| 9 | Whether participants formed a consecutive, random, or convenience series | Supplementary Material 3, Recruitment: prospective recruitment was consecutive; the earlier cohort underwent retrospective selection from prospectively banked urine. A consecutive source series for the earlier cohort is not established. |
| 10a | Index test, in sufficient detail to allow replication | Patients and methods, Urinary proteomic biomarker models and clinical predictors and External validation and updating of nomograms; Supplementary Material 3: unchanged classifiers, published cutoffs, original and intercept-recalibrated dual-biomarker equations, units and probability conversion. |
| 10b | Reference standard, in sufficient detail to allow replication | Patients and methods - Study design and cohorts and Study outcomes; Supplementary Methods (Supplementary material 3): biopsy histopathology, systematic/targeted sampling and local ISUP grading. |
| 11 | Rationale for choosing the reference standard (if alternatives exist) | Patients and methods, Study outcomes: biopsy histopathology was the diagnostic reference standard. Discussion acknowledges biopsy sampling limitations. |
| 12a | Definition of and rationale for test positivity cut-offs or result categories of the index test, distinguishing pre-specified from exploratory | Patients and methods, Predictors and Clinical utility: 0.007 and −0.07 are published score cutoffs; probability thresholds 5%–20% were chosen post hoc, not prospectively prespecified or independently validated. |
| 12b | Definition of and rationale for test positivity cut-offs or result categories of the reference standard, distinguishing pre-specified from exploratory | Patients and methods - Study outcomes: biopsy-detected PCa was the primary endpoint; csPCa was defined as ISUP grade group ≥ 2 and was the clinically prioritized secondary endpoint. |
| 13a | Whether clinical information and reference standard results were available to the performers or readers of the index test | Patients and methods - Study design and cohorts; Supplementary Methods (Supplementary material 3): CE-MS analysis and biomarker score calculation were blinded to clinical and pathology information. |
| 13b | Whether clinical information and index test results were available to the assessors of the reference standard | Patients and methods - Study design and cohorts; Supplementary Methods (Supplementary material 3): pathologists did not have biomarker score results. |
| 14 | Methods for estimating or comparing measures of diagnostic accuracy | Patients and methods, Statistical analysis and MRI integration; Supplementary Material 3: DeLong AUC CIs, exact operating-characteristic CIs, LR tests for nested fitted models, original calibration, intercept updating and 2,000 bootstrap resamples for optimism correction. |
| 15 | How indeterminate index test or reference standard results were handled | Patients and methods, Study outcomes; Figure 1: both urinary scores and binary biopsy outcomes were complete in the 262 analysed patients; three prospective records without paired scores were excluded. |
| 16 | How missing data on the index test and reference standard were handled | **Patients and methods (Study outcomes; Clinical utility and subgroup analyses):** Three of 164 prospective records were excluded because paired urinary biomarker scores were unavailable. Both biomarker scores and both biopsy outcomes (any PCa and csPCa) were complete in all 262 analysed patients. No statistical imputation was performed. |
| 17 | Any analyses of variability in diagnostic accuracy, distinguishing pre-specified from exploratory | Patients and methods, Clinical utility and subgroup analyses; Supplementary Tables S2–S6, S8 and Supplementary Figures S1–S4: cohort-specific evaluation and exploratory MRI, centre, threshold, tertile and complementarity analyses without subgroup refitting. |
| 18 | Intended sample size and how it was determined | Patients and methods, Statistical analysis: previously published prospective calculation required 161 evaluable patients; not designed for these subgroup/model-development questions. Supplementary Material 3 distinguishes the recruitment target of 170 from available clinical records. |
| 19 | Flow of participants, using a diagram | Figure 1: ONCOVER 823 clinical participants and 721 complete development records; FIS 101 retrospective-analysis participants plus 164 prospective clinical records, three excluded for unavailable paired urinary scores and 161 analysed. |
| 20 | Baseline demographic and clinical characteristics of participants | Table 1: median (Q1–Q3) and n (%), including biopsy type. Supplementary Table S6 gives centre-specific characteristics. |
| 21a | Distribution of severity of disease in those with the target condition | Table 1 reports ISUP grade groups 1–5; Patients and methods, Study outcomes defines csPCa as ISUP grade group ≥2. |
| 21b | Distribution of alternative diagnoses in those without the target condition | Table 1 reports participants without PCa as No PCa. A further breakdown of alternative benign histopathological diagnoses is not provided. |
| 22 | Time interval and any clinical interventions between index test and reference standard | Patients and methods - Study design and cohorts; Supplementary Methods (Supplementary material 3): urine collection preceded biopsy by 30-60 minutes, without prostate massage or DRE; no relevant intervening PCa-related procedure occurred in the study pathway. |
| 23 | Cross tabulation of the index test results (or their distribution) by the results of the reference standard | Table 2 and Supplementary Tables S1–S3 and S8 provide classification counts or biopsy consequences. Supplementary Figure S4 shows published-score complementarity. |
| 24 | Estimates of diagnostic accuracy and their precision (such as 95% confidence intervals) | Table 2, Supplementary Tables S1–S6, S8 and Figures 2–4 report accuracy estimates, operating characteristics or calibration. Supplementary Table S7 reports LR tests. Bootstrap intercept intervals and corrected MRI AUCs appear in the main Results. |
| 25 | Any adverse events from performing the index test or the reference standard | Adverse events were not available for this secondary analysis. |
| 26 | Study limitations, including sources of potential bias, statistical uncertainty, and generalisability | Discussion, Limitations: recruitment, biopsy sampling, local pathology, centre case mix, small MRI strata, classifier-development overlap, post hoc and unadjusted tests, and same-patient recalibration/MRI modelling. Supplementary Material 3 provides further source-data qualifications. |
| 27 | Implications for practice, including the intended use and clinical role of the index test | Discussion and Conclusions: retained discrimination does not validate transferable risk thresholds; recalibrated and MRI models require independent evaluation before clinical use. |
| 28 | Registration number and name of registry | Supplementary Material 3: registration details for this secondary analysis were not available; no registry or registration number is reported. |
| 29 | Where the full study protocol can be accessed | Published cohort reports describe recruitment/procedures. |
| 30 | Sources of funding and other support; role of funders | Declarations, Funding and Role of the funders: funders and grants are identified; funders had no role in design, data collection, analysis, interpretation, writing or the submission decision. |
