## Supplementary Material 2 for "Urinary proteomics in the MRI era: External validation of CE-MS-derived biomarkers and risk nomograms for prostate cancer diagnosis"

**TRIPOD+AI reporting checklist**

| Item | Topic | Location and status |
| --- | --- | --- |
| 1 | Title | Manuscript title identifies external validation, urinary proteomics and prostate cancer; target population specified in Abstract. |
| 2 | Abstract | Structured abstract reports cohorts, original validation, updating, 2,000 bootstrap resamples, AUCs, calibration and limitations. |
| 3a–c | Rationale and context | Introduction describes MRI pathways and complementary urinary tests. Socioeconomic/ethnic inequality data were not analysed; no fairness claim is made. |
| 4 | Objectives | Introduction final paragraph separates validation, updating, MRI development and exploratory subgroup/centre analyses. |
| 5a–b | Data sources and dates | Patients and methods and Supplementary Material 3 distinguish ONCOVER and both FIS cohorts, centres and collection periods. |
| 6a–c | Setting and eligibility | Cohort-specific referral, biopsy-naive status, PSA/MRI criteria and biopsy sampling described. This is pre-biopsy diagnosis, not treatment-outcome modelling. |
| 7 | Data preparation | Supplementary Material 3 |
| 8a–c | Outcome assessment | Any PCa and csPCa at index biopsy defined; local urologic pathologists and blinding described. Detailed assessor demographics were not available. |
| 9a–c | Predictors | Predictor definitions, units, continuous/ordinal coding, published scores and clinical rationale given. Detailed MRI-reader demographics are not established. |
| 10 | Sample size | Published prospective calculation described; explicitly not powered for current model development/subgroups. ONCOVER and FIS available sample sizes reported. |
| 11 | Missing data | Figure 1 excludes three prospective clinical records without paired urinary scores. No statistical imputation is reported. |
| 12a–c | Fitting and validation | Fixed external equations were first evaluated; intercept updates and specified logistic models were fitted in FIS; no variable selection/tuning. Ordinary 2,000-resample bootstrap repeats all updating/fitting steps. |
| 12d | Centres | Methods and Table S6: full-FIS predictions evaluated by centre without within-centre fitting; unpaired AUC comparisons. |
| 12e | Performance measures | AUCs, DeLong intervals, calibration plots and bootstrap intercept intervals, LR comparisons and optimism-corrected net benefit are reported. Threshold CIs condition on fitted predictions. |
| 12f–g | Updating and equations | Supplementary Material 3 gives the original and recalibrated dual-biomarker constants, fixed slopes and probability conversion. |
| 13 | Class imbalance | No resampling/reweighting method to balance outcomes was applied. Intercept updating addresses average-risk mismatch. |
| 14 | Fairness | Formal sociodemographic fairness analyses were not performed; relevant demographic data are not established. Generalizability and case-mix limitations are discussed. |
| 15 | Outputs and cutoffs | Probabilities; 5%–20% range is post hoc, not a validated clinical decision range. Published score cutoffs are distinguished from probability thresholds. |
| 16 | Development versus evaluation | ONCOVER lacked MRI and overlapped with biomarker training; FIS is independent and MRI-selected with higher cancer prevalence. Classifier overlap is explicitly disclosed. |
| 17 | Ethics | Declarations, Ethics approval and consent to participate: original ONCOVER protocol 30/1992 is reported, and the manuscript states approval no. 340, reference 5454, for both FIS cohorts with written consent. |
| 18a–b | Funding and conflicts | Declarations, Funding, Competing interests and Role of the funders identify support and conflicts and state no funder role. |
| 18c–d | Protocol and registration | Separate secondary-analysis protocol/registration not reported. |
| 18e–f | Data and code access | Declarations, Data access and code availability: Enrique Gomez-Gomez and Bartosz Małkiewicz had full data access and that de-identified data and analysis code are available on reasonable request subject to applicable safeguards. No public repository is reported |
| 19 | Patient involvement | Patient/public involvement in design or reporting was not established. |
| 20a–c | Participants | Figure 1 and Tables 1/S6 report flow, characteristics and outcomes; ONCOVER versus FIS prevalence and setting differences are discussed. Full development-descriptor table remains available in prior publications. |
| 21 | Analysis denominators | Full FIS analysis: 262 patients, 213 any-PCa and 130 csPCa cases. Development analysis: 721 complete ONCOVER records. Tables provide subgroup denominators. |
| 22 | Model specification | The original and intercept-recalibrated dual-biomarker equations are given in Supplementary Material 3. Code access is described in the declaration. Proprietary SVM parameters are not openly released. |
| 23a–b | Performance and heterogeneity | Main Results, Figures 2–4 and Supplementary Tables S1–S6, S8 report discrimination, calibration, operating characteristics and subgroup or centre results; Supplementary Table S7 reports nested LR comparisons. |
| 24 | Updating results | Results and Supplementary Material 3 report intercept additions of 2.560604 and 1.999288, bootstrap CIs, updated constants and calibration plots. |
| 25 | Interpretation | Discussion separates ranking, absolute risk and internally assessed thresholds. Cross-study superiority and clinical safety are not claimed. |
| 26 | Limitations | Discussion acknowledges case mix, biopsy reference limitations, small strata, training overlap, post hoc unadjusted tests and same-patient recalibration/MRI fitting. |
| 27a–c | Use and next steps | Independent validation and prospective assessment is required. |
