## Supplementary Material 3 for "Urinary proteomics in the MRI era: External validation of CE-MS-derived biomarkers and risk nomograms for prostate cancer diagnosis"

**Supplementary Methods**

The earlier FIS cohort used urine prospectively collected during June 2021–July 2022, with retrospective selection of 101 biopsy-naive men with suitable MRI ^1^. Referral was based on suspicious DRE, PSA >10 ng/mL, or PSA 3–10 ng/mL with a low free-to-total PSA ratio. The second cohort consecutively recruited biopsy-naive men during January 2022–March 2025 with PSA <20 ng/mL, using ERSPC3/4 plus DRE assessment (csPCa risk ≥4%); PI-RADS ≤2 required PSAD ≥0.15 ng/mL/cm³ ^2^. There were 164 prospective clinical records and 161 paired urinary-score records; three clinical records without paired scores were excluded. The published sample-size target was 170, with 161 evaluable participants required.

Both FIS cohort reports describe systematic biopsy without an MRI-suspicious lesion and targeted plus systematic sampling when a lesion was present ^1,2^. Individual recorded biopsy types are summarized in **Table 1**. Local urologic pathologists assigned ISUP grades. CE-MS scoring was blinded to clinical/pathology information, and pathologists did not have biomarker results. Urine preceded biopsy by 30–60 minutes without preceding prostate massage or DRE. The 24 prospective cancers with initially missing grade entries were included throughout and after exclusion of these cases (n=238), the locked nomogram AUCs were 0.88 for any PCa and 0.85 for csPCa. No relevant intervening PCa-related procedure was reported.

Urinary peptides were matched by molecular mass, calibrated migration time and normalized intensity and scored using the existing MosaCluster support vector machine classifiers ^3,4^. The classifiers and published cutoffs (0.007 and −0.07) were unchanged. ONCOVER included participants used during classifier development: 543 in 19-BM training, and 413 in 181-BM discovery/training; the 181-BM peptide–grade correlation analysis also used the full 823-patient cohort.

Low/equivocal MRI comprised PI-RADS 1–3; categories 1–2, 3, 4 and 5 were also assessed. All probability-based clinical analyses used the intercept-recalibrated csPCa nomogram or FIS-developed MRI models across a common exploratory 5%–20% range. Probabilities below the threshold defer biopsy. Benign, ISUP 1 and missed csPCa sum to deferrals; sensitivity uses csPCa cases, specificity non-csPCa cases, PPV test-positive and NPV test-negative patients.

Threshold selection, MRI strata, centre analyses, tertiles and Youden exploration were post hoc. The common 5%–20% range was chosen post hoc. Weighted net biopsies avoided equal 100 times the difference from biopsy-all net benefit divided by threshold odds. This measure penalizes missed csPCa and is not an actual deferral count. Integer counts and exact binomial intervals are apparent, conditional on fitted/recalibrated predictions. Centre groups used site specific identifiers, with no centre-specific fitting. MRI-positive tertiles were equal-sized rank groups. Registration details and a separate full protocol for this secondary analysis were not reported. Biomarker complementarity was described using four groups defined by whether each raw score was below or at/above its published cutoff (181-BM: 0.007; 19-BM: −0.07), with cancer proportions and exact binomial 95% CIs in each group (**Supplementary Figure S4B**).

**Original and intercept recalibrated nomogram equations**

ONCOVER contained no MRI predictor. The original any-PCa linear predictor was L = −4.3761 + 2.0622 × 181-BM + 0.48601 × 19-BM + 5.33135 × PSAD + 0.044112 × age. For csPCa, L = −6.8848 + 1.20447 × 181-BM + 1.14898 × 19-BM + 5.09042 × PSAD + 0.066362 × age. Probability is p = 1/[1 + exp(^−L^)]. Age is measured in years, PSAD in ng/mL/cm³. Original validation used these equations unchanged. Intercept updating then added 2.560604 for any PCa and 1.999288 for csPCa, producing constants −1.815496 and −4.885512, respectively, with all predictor coefficients unchanged.

**Calibration and bootstrap validation**

Calibration was estimated by logistic regression with the original linear predictor as an offset. Grouped plots used ten equal-count risk groups and exact binomial 95% intervals. Intercept updating was fitted in all FIS patients and therefore matched the observed average risk by construction. Two thousand ordinary patient-level bootstrap resamples repeated each intercept update and each MRI-model fit. Performance was measured in the resample and in the original data using the resample-fitted model; mean resample-minus-original performance was subtracted from the original apparent estimate. The same procedure was used for AUC and threshold-specific net benefit. Percentile bootstrap intervals were calculated for the intercept adjustment and calibration slope.

**MRI models and incremental testing**

PI-RADS was entered as an ordinal score; PSAD, age and biomarker scores were continuous. There was no variable selection, penalization, nonlinear transformation or interaction search. The added 181-BM coefficient was tested by LR comparison of nested FIS fits, both for 19-BM+MRI and for 19-BM+MRI+PSAD+age. These are predictor-level additions to newly fitted models. They are not an extension of the exact published 19-BM+MRI coefficients.

**Supplementary Results**

In all FIS participants, the intercept-recalibrated csPCa nomogram would defer 8/262, 24/262, 38/262 and 56/262 biopsies at 5%, 10%, 15% and 20%, missing 0/130, 0/130, 1/130 and 4/130 csPCa, respectively. In PI-RADS 1–3, corresponding deferrals were 1/43, 4/43, 7/43 and 12/43, with 0/10, 0/10, 1/10 and 1/10 missed. At 5% or 10%, observed subgroup sensitivity was 100%, but its exact 95% CI was (0.69–1.00).

In PI-RADS 4, the FIS-developed dual-biomarker MRI model would defer 5/130, 15/130, 25/130 and 35/130 biopsies at 5%, 10%, 15% and 20%, missing 0/54, 0/54, 0/54 and 1/54 csPCa, respectively (**Supplementary Table S3**). At 20%, optimism-corrected full-cohort weighted net biopsies avoided per 100 were 13.3 for the intercept-updated nomogram and 16.5 for the dual-biomarker MRI model.

Among 219 PI-RADS 4–5 patients, low, middle and high 181-BM tertiles each contained 73 patients. Any-PCa proportions were 54/73, 68/73 and 71/73; csPCa proportions were 23/73, 44/73 and 53/73 (both trend P<0.001; **Supplementary Figure S3**). Published-score complementarity is shown in **Supplementary Figure S4B**. Stand-alone 181-BM csPCa AUC in PI-RADS 1–3 was 0.521 (95% CI 0.335–0.708; **Supplementary Table S5**).

4. Frantzi M, Gomez Gomez E, Blanca Pedregosa A, et al. CE-MS-based urinary biomarkers to distinguish non-significant from significant prostate cancer. Br J Cancer.

**Supplementary Table S1. Apparent** csPCa operating characteristics of FIS-developed MRI models **at** 5%, 10%, 15**%** and 20% **risk.**

| **Model / threshold** | **Sensitivity (95% CI)** | **Specificity (95% CI)** | **PPV (95% CI)** | **NPV (95% CI)** | **TP/FP/TN/FN** |
| --- | --- | --- | --- | --- | --- |
| PI-RADS only; 5% | 1.00 (0.97–1.00) | 0.01 (0.00–0.04) | 0.50 (0.44–0.56) | 1.00 (0.03–1.00) | 130/131/1/0 |
| PI-RADS only; 10% | 1.00 (0.97–1.00) | 0.01 (0.00–0.04) | 0.50 (0.44–0.56) | 1.00 (0.03–1.00) | 130/131/1/0 |
| PI-RADS only; 15% | 0.97 (0.92–0.99) | 0.13 (0.08–0.20) | 0.52 (0.46–0.59) | 0.81 (0.58–0.95) | 126/115/17/4 |
| PI-RADS only; 20% | 0.97 (0.92–0.99) | 0.13 (0.08–0.20) | 0.52 (0.46–0.59) | 0.81 (0.58–0.95) | 126/115/17/4 |
| MRI+PSAD; 5% | 1.00 (0.97–1.00) | 0.00 (0.00–0.03) | 0.50 (0.43–0.56) | Not estimable | 130/132/0/0 |
| MRI+PSAD; 10% | 1.00 (0.97–1.00) | 0.02 (0.00–0.06) | 0.50 (0.44–0.56) | 1.00 (0.29–1.00) | 130/129/3/0 |
| MRI+PSAD; 15% | 0.98 (0.93–1.00) | 0.13 (0.08–0.20) | 0.52 (0.46–0.59) | 0.85 (0.62–0.97) | 127/115/17/3 |
| MRI+PSAD; 20% | 0.97 (0.92–0.99) | 0.14 (0.09–0.22) | 0.53 (0.46–0.59) | 0.83 (0.61–0.95) | 126/113/19/4 |
| MRI+PSAD+age; 5% | 1.00 (0.97–1.00) | 0.00 (0.00–0.03) | 0.50 (0.43–0.56) | Not estimable | 130/132/0/0 |
| MRI+PSAD+age; 10% | 0.99 (0.96–1.00) | 0.05 (0.02–0.10) | 0.51 (0.44–0.57) | 0.86 (0.42–1.00) | 129/126/6/1 |
| MRI+PSAD+age; 15% | 0.98 (0.95–1.00) | 0.11 (0.07–0.18) | 0.52 (0.46–0.59) | 0.88 (0.64–0.99) | 128/117/15/2 |
| MRI+PSAD+age; 20% | 0.97 (0.92–0.99) | 0.17 (0.11–0.24) | 0.53 (0.47–0.60) | 0.85 (0.65–0.96) | 126/110/22/4 |
| 181-BM+MRI+PSAD+age; 5% | 0.99 (0.96–1.00) | 0.03 (0.01–0.08) | 0.50 (0.44–0.56) | 0.80 (0.28–0.99) | 129/128/4/1 |
| 181-BM+MRI+PSAD+age; 10% | 0.99 (0.96–1.00) | 0.08 (0.04–0.13) | 0.51 (0.45–0.58) | 0.91 (0.59–1.00) | 129/122/10/1 |
| 181-BM+MRI+PSAD+age; 15% | 0.98 (0.93–1.00) | 0.15 (0.10–0.22) | 0.53 (0.47–0.60) | 0.87 (0.66–0.97) | 127/112/20/3 |
| 181-BM+MRI+PSAD+age; 20% | 0.97 (0.92–0.99) | 0.23 (0.16–0.31) | 0.55 (0.49–0.62) | 0.88 (0.73–0.97) | 126/102/30/4 |
| 19-BM+MRI+PSAD+age; 5% | 1.00 (0.97–1.00) | 0.09 (0.05–0.15) | 0.52 (0.46–0.58) | 1.00 (0.74–1.00) | 130/120/12/0 |
| 19-BM+MRI+PSAD+age; 10% | 0.98 (0.95–1.00) | 0.18 (0.12–0.26) | 0.54 (0.48–0.61) | 0.92 (0.75–0.99) | 128/108/24/2 |
| 19-BM+MRI+PSAD+age; 15% | 0.98 (0.93–1.00) | 0.31 (0.23–0.40) | 0.58 (0.51–0.65) | 0.93 (0.81–0.99) | 127/91/41/3 |
| 19-BM+MRI+PSAD+age; 20% | 0.94 (0.88–0.97) | 0.46 (0.38–0.55) | 0.63 (0.56–0.70) | 0.88 (0.78–0.95) | 122/71/61/8 |
| 181-BM+19-BM+MRI+PSAD+age; 5% | 1.00 (0.97–1.00) | 0.10 (0.05–0.16) | 0.52 (0.46–0.59) | 1.00 (0.75–1.00) | 130/119/13/0 |
| 181-BM+19-BM+MRI+PSAD+age; 10% | 0.98 (0.95–1.00) | 0.23 (0.17–0.32) | 0.56 (0.49–0.62) | 0.94 (0.80–0.99) | 128/101/31/2 |
| 181-BM+19-BM+MRI+PSAD+age; 15% | 0.97 (0.92–0.99) | 0.40 (0.32–0.49) | 0.61 (0.54–0.68) | 0.93 (0.83–0.98) | 126/79/53/4 |
| 181-BM+19-BM+MRI+PSAD+age; 20% | 0.96 (0.91–0.99) | 0.52 (0.43–0.60) | 0.66 (0.59–0.73) | 0.93 (0.85–0.98) | 125/64/68/5 |

Models were fitted in all 262 FIS patients (130 csPCa). Positive means risk at or above the stated threshold. CIs are exact Clopper–Pearson intervals conditional on fitted predictions and do not incorporate fitting uncertainty. TP/FP/TN/FN are true positives/false positives/true negatives/false negatives. All probability thresholds are post hoc.

**Supplementary Table S2.** Apparent biopsy consequences of the intercept-recalibrated csPCa dual-nomogram across 5%–20% risk thresholds**.**

| **Group / threshold** | **n / csPCa** | **Deferred** | **Benign / ISUP 1 deferred** | **csPCa detected / missed** | **Sensitivity (95% CI)** |
| --- | --- | --- | --- | --- | --- |
| Combined; 5% | 262 / 130 | 8/262 | 6 / 2 | 130 / 0 | 1.00 (0.97–1.00) |
| Combined; 10% | 262 / 130 | 24/262 | 14 / 10 | 130 / 0 | 1.00 (0.97–1.00) |
| Combined; 15% | 262 / 130 | 38/262 | 18 / 19 | 129 / 1 | 0.99 (0.96–1.00) |
| Combined; 20% | 262 / 130 | 56/262 | 25 / 27 | 126 / 4 | 0.97 (0.92–0.99) |
| PI-RADS 1–2; 5% | 21 / 4 | 1/21 | 1 / 0 | 4 / 0 | 1.00 (0.40–1.00) |
| PI-RADS 1–2; 10% | 21 / 4 | 3/21 | 3 / 0 | 4 / 0 | 1.00 (0.40–1.00) |
| PI-RADS 1–2; 15% | 21 / 4 | 4/21 | 4 / 0 | 4 / 0 | 1.00 (0.40–1.00) |
| PI-RADS 1–2; 20% | 21 / 4 | 5/21 | 5 / 0 | 4 / 0 | 1.00 (0.40–1.00) |
| PI-RADS 1–3; 5% | 43 / 10 | 1/43 | 1 / 0 | 10 / 0 | 1.00 (0.69–1.00) |
| PI-RADS 1–3; 10% | 43 / 10 | 4/43 | 4 / 0 | 10 / 0 | 1.00 (0.69–1.00) |
| PI-RADS 1–3; 15% | 43 / 10 | 7/43 | 6 / 0 | 9 / 1 | 0.90 (0.55–1.00) |
| PI-RADS 1–3; 20% | 43 / 10 | 12/43 | 10 / 1 | 9 / 1 | 0.90 (0.55–1.00) |
| PI-RADS 3; 5% | 22 / 6 | 0/22 | 0 / 0 | 6 / 0 | 1.00 (0.54–1.00) |
| PI-RADS 3; 10% | 22 / 6 | 1/22 | 1 / 0 | 6 / 0 | 1.00 (0.54–1.00) |
| PI-RADS 3; 15% | 22 / 6 | 3/22 | 2 / 0 | 5 / 1 | 0.83 (0.36–1.00) |
| PI-RADS 3; 20% | 22 / 6 | 7/22 | 5 / 1 | 5 / 1 | 0.83 (0.36–1.00) |

Original ONCOVER slopes for raw 181-BM, raw 19-BM, PSAD and age were retained; the intercept was updated using all FIS outcomes. MRI is not a predictor. Deferral means probability below the stated threshold. Benign, ISUP 1 and missed csPCa sum to deferrals. Sensitivity CIs are exact binomial intervals conditional on the updated predictions, not external-validation intervals. No subgroup refitting was performed. Groups overlap and small csPCa counts limit precision.

***Supplementary Table S3.*** *Apparent biopsy consequences* of FIS-developed MRI *models* within *MRI strata* across 5%–20% csPCa risk*.*

| **Stratum / model** | **n / csPCa** | **Risk threshold** | **Deferred** | **Benign / ISUP 1 deferred** | **csPCa detected / missed** |
| --- | --- | --- | --- | --- | --- |
| PI-RADS 1–2; MRI+PSAD+age | 21 / 4 | 5% | 0/21 | 0 / 0 | 4 / 0 |
| PI-RADS 1–2; MRI+PSAD+age | 21 / 4 | 10% | 7/21 | 4 / 2 | 3 / 1 |
| PI-RADS 1–2; MRI+PSAD+age | 21 / 4 | 15% | 17/21 | 10 / 5 | 2 / 2 |
| PI-RADS 1–2; MRI+PSAD+age | 21 / 4 | 20% | 21/21 | 11 / 6 | 0 / 4 |
| PI-RADS 1–2; 181-BM+MRI+PSAD+age | 21 / 4 | 5% | 5/21 | 4 / 0 | 3 / 1 |
| PI-RADS 1–2; 181-BM+MRI+PSAD+age | 21 / 4 | 10% | 9/21 | 7 / 1 | 3 / 1 |
| PI-RADS 1–2; 181-BM+MRI+PSAD+age | 21 / 4 | 15% | 12/21 | 9 / 1 | 2 / 2 |
| PI-RADS 1–2; 181-BM+MRI+PSAD+age | 21 / 4 | 20% | 15/21 | 9 / 3 | 1 / 3 |
| PI-RADS 1–2; 19-BM+MRI+PSAD+age | 21 / 4 | 5% | 8/21 | 6 / 2 | 4 / 0 |
| PI-RADS 1–2; 19-BM+MRI+PSAD+age | 21 / 4 | 10% | 11/21 | 7 / 3 | 3 / 1 |
| PI-RADS 1–2; 19-BM+MRI+PSAD+age | 21 / 4 | 15% | 13/21 | 8 / 3 | 2 / 2 |
| PI-RADS 1–2; 19-BM+MRI+PSAD+age | 21 / 4 | 20% | 17/21 | 10 / 5 | 2 / 2 |
| PI-RADS 1–2; 181-BM+19-BM+MRI+PSAD+age | 21 / 4 | 5% | 7/21 | 6 / 1 | 4 / 0 |
| PI-RADS 1–2; 181-BM+19-BM+MRI+PSAD+age | 21 / 4 | 10% | 12/21 | 9 / 2 | 3 / 1 |
| PI-RADS 1–2; 181-BM+19-BM+MRI+PSAD+age | 21 / 4 | 15% | 16/21 | 10 / 3 | 1 / 3 |
| PI-RADS 1–2; 181-BM+19-BM+MRI+PSAD+age | 21 / 4 | 20% | 18/21 | 11 / 4 | 1 / 3 |
| PI-RADS 1–3; MRI+PSAD+age | 43 / 10 | 5% | 0/43 | 0 / 0 | 10 / 0 |
| PI-RADS 1–3; MRI+PSAD+age | 43 / 10 | 10% | 7/43 | 4 / 2 | 9 / 1 |
| PI-RADS 1–3; MRI+PSAD+age | 43 / 10 | 15% | 17/43 | 10 / 5 | 8 / 2 |
| PI-RADS 1–3; MRI+PSAD+age | 43 / 10 | 20% | 26/43 | 15 / 7 | 6 / 4 |
| PI-RADS 1–3; 181-BM+MRI+PSAD+age | 43 / 10 | 5% | 5/43 | 4 / 0 | 9 / 1 |
| PI-RADS 1–3; 181-BM+MRI+PSAD+age | 43 / 10 | 10% | 11/43 | 9 / 1 | 9 / 1 |
| PI-RADS 1–3; 181-BM+MRI+PSAD+age | 43 / 10 | 15% | 19/43 | 16 / 1 | 8 / 2 |
| PI-RADS 1–3; 181-BM+MRI+PSAD+age | 43 / 10 | 20% | 25/43 | 18 / 4 | 7 / 3 |
| PI-RADS 1–3; 19-BM+MRI+PSAD+age | 43 / 10 | 5% | 9/43 | 7 / 2 | 10 / 0 |
| PI-RADS 1–3; 19-BM+MRI+PSAD+age | 43 / 10 | 10% | 15/43 | 9 / 4 | 8 / 2 |
| PI-RADS 1–3; 19-BM+MRI+PSAD+age | 43 / 10 | 15% | 21/43 | 13 / 5 | 7 / 3 |
| PI-RADS 1–3; 19-BM+MRI+PSAD+age | 43 / 10 | 20% | 29/43 | 18 / 8 | 7 / 3 |
| PI-RADS 1–3; 181-BM+19-BM+MRI+PSAD+age | 43 / 10 | 5% | 8/43 | 7 / 1 | 10 / 0 |
| PI-RADS 1–3; 181-BM+19-BM+MRI+PSAD+age | 43 / 10 | 10% | 17/43 | 12 / 3 | 8 / 2 |
| PI-RADS 1–3; 181-BM+19-BM+MRI+PSAD+age | 43 / 10 | 15% | 29/43 | 20 / 5 | 6 / 4 |
| PI-RADS 1–3; 181-BM+19-BM+MRI+PSAD+age | 43 / 10 | 20% | 32/43 | 22 / 6 | 6 / 4 |
| PI-RADS 3; MRI+PSAD+age | 22 / 6 | 5% | 0/22 | 0 / 0 | 6 / 0 |
| PI-RADS 3; MRI+PSAD+age | 22 / 6 | 10% | 0/22 | 0 / 0 | 6 / 0 |
| PI-RADS 3; MRI+PSAD+age | 22 / 6 | 15% | 0/22 | 0 / 0 | 6 / 0 |
| PI-RADS 3; MRI+PSAD+age | 22 / 6 | 20% | 5/22 | 4 / 1 | 6 / 0 |
| PI-RADS 3; 181-BM+MRI+PSAD+age | 22 / 6 | 5% | 0/22 | 0 / 0 | 6 / 0 |
| PI-RADS 3; 181-BM+MRI+PSAD+age | 22 / 6 | 10% | 2/22 | 2 / 0 | 6 / 0 |
| PI-RADS 3; 181-BM+MRI+PSAD+age | 22 / 6 | 15% | 7/22 | 7 / 0 | 6 / 0 |
| PI-RADS 3; 181-BM+MRI+PSAD+age | 22 / 6 | 20% | 10/22 | 9 / 1 | 6 / 0 |
| PI-RADS 3; 19-BM+MRI+PSAD+age | 22 / 6 | 5% | 1/22 | 1 / 0 | 6 / 0 |
| PI-RADS 3; 19-BM+MRI+PSAD+age | 22 / 6 | 10% | 4/22 | 2 / 1 | 5 / 1 |
| PI-RADS 3; 19-BM+MRI+PSAD+age | 22 / 6 | 15% | 8/22 | 5 / 2 | 5 / 1 |
| PI-RADS 3; 19-BM+MRI+PSAD+age | 22 / 6 | 20% | 12/22 | 8 / 3 | 5 / 1 |
| PI-RADS 3; 181-BM+19-BM+MRI+PSAD+age | 22 / 6 | 5% | 1/22 | 1 / 0 | 6 / 0 |
| PI-RADS 3; 181-BM+19-BM+MRI+PSAD+age | 22 / 6 | 10% | 5/22 | 3 / 1 | 5 / 1 |
| PI-RADS 3; 181-BM+19-BM+MRI+PSAD+age | 22 / 6 | 15% | 13/22 | 10 / 2 | 5 / 1 |
| PI-RADS 3; 181-BM+19-BM+MRI+PSAD+age | 22 / 6 | 20% | 14/22 | 11 / 2 | 5 / 1 |
| PI-RADS 4–5; MRI+PSAD+age | 219 / 120 | 5% | 0/219 | 0 / 0 | 120 / 0 |
| PI-RADS 4–5; MRI+PSAD+age | 219 / 120 | 10% | 0/219 | 0 / 0 | 120 / 0 |
| PI-RADS 4–5; MRI+PSAD+age | 219 / 120 | 15% | 0/219 | 0 / 0 | 120 / 0 |
| PI-RADS 4–5; MRI+PSAD+age | 219 / 120 | 20% | 0/219 | 0 / 0 | 120 / 0 |
| PI-RADS 4–5; 181-BM+MRI+PSAD+age | 219 / 120 | 5% | 0/219 | 0 / 0 | 120 / 0 |
| PI-RADS 4–5; 181-BM+MRI+PSAD+age | 219 / 120 | 10% | 0/219 | 0 / 0 | 120 / 0 |
| PI-RADS 4–5; 181-BM+MRI+PSAD+age | 219 / 120 | 15% | 4/219 | 3 / 0 | 119 / 1 |
| PI-RADS 4–5; 181-BM+MRI+PSAD+age | 219 / 120 | 20% | 9/219 | 7 / 1 | 119 / 1 |
| PI-RADS 4–5; 19-BM+MRI+PSAD+age | 219 / 120 | 5% | 3/219 | 2 / 1 | 120 / 0 |
| PI-RADS 4–5; 19-BM+MRI+PSAD+age | 219 / 120 | 10% | 11/219 | 7 / 4 | 120 / 0 |
| PI-RADS 4–5; 19-BM+MRI+PSAD+age | 219 / 120 | 15% | 23/219 | 8 / 15 | 120 / 0 |
| PI-RADS 4–5; 19-BM+MRI+PSAD+age | 219 / 120 | 20% | 40/219 | 10 / 25 | 115 / 5 |
| PI-RADS 4–5; 181-BM+19-BM+MRI+PSAD+age | 219 / 120 | 5% | 5/219 | 3 / 2 | 120 / 0 |
| PI-RADS 4–5; 181-BM+19-BM+MRI+PSAD+age | 219 / 120 | 10% | 16/219 | 9 / 7 | 120 / 0 |
| PI-RADS 4–5; 181-BM+19-BM+MRI+PSAD+age | 219 / 120 | 15% | 28/219 | 10 / 18 | 120 / 0 |
| PI-RADS 4–5; 181-BM+19-BM+MRI+PSAD+age | 219 / 120 | 20% | 41/219 | 14 / 26 | 119 / 1 |
| PI-RADS 4; MRI+PSAD+age | 130 / 54 | 5% | 0/130 | 0 / 0 | 54 / 0 |
| PI-RADS 4; MRI+PSAD+age | 130 / 54 | 10% | 0/130 | 0 / 0 | 54 / 0 |
| PI-RADS 4; MRI+PSAD+age | 130 / 54 | 15% | 0/130 | 0 / 0 | 54 / 0 |
| PI-RADS 4; MRI+PSAD+age | 130 / 54 | 20% | 0/130 | 0 / 0 | 54 / 0 |
| PI-RADS 4; 181-BM+MRI+PSAD+age | 130 / 54 | 5% | 0/130 | 0 / 0 | 54 / 0 |
| PI-RADS 4; 181-BM+MRI+PSAD+age | 130 / 54 | 10% | 0/130 | 0 / 0 | 54 / 0 |
| PI-RADS 4; 181-BM+MRI+PSAD+age | 130 / 54 | 15% | 4/130 | 3 / 0 | 53 / 1 |
| PI-RADS 4; 181-BM+MRI+PSAD+age | 130 / 54 | 20% | 8/130 | 7 / 0 | 53 / 1 |
| PI-RADS 4; 19-BM+MRI+PSAD+age | 130 / 54 | 5% | 3/130 | 2 / 1 | 54 / 0 |
| PI-RADS 4; 19-BM+MRI+PSAD+age | 130 / 54 | 10% | 11/130 | 7 / 4 | 54 / 0 |
| PI-RADS 4; 19-BM+MRI+PSAD+age | 130 / 54 | 15% | 22/130 | 8 / 14 | 54 / 0 |
| PI-RADS 4; 19-BM+MRI+PSAD+age | 130 / 54 | 20% | 36/130 | 9 / 22 | 49 / 5 |
| PI-RADS 4; 181-BM+19-BM+MRI+PSAD+age | 130 / 54 | 5% | 5/130 | 3 / 2 | 54 / 0 |
| PI-RADS 4; 181-BM+19-BM+MRI+PSAD+age | 130 / 54 | 10% | 15/130 | 9 / 6 | 54 / 0 |
| PI-RADS 4; 181-BM+19-BM+MRI+PSAD+age | 130 / 54 | 15% | 25/130 | 9 / 16 | 54 / 0 |
| PI-RADS 4; 181-BM+19-BM+MRI+PSAD+age | 130 / 54 | 20% | 35/130 | 13 / 21 | 53 / 1 |
| PI-RADS 5; MRI+PSAD+age | 89 / 66 | 5% | 0/89 | 0 / 0 | 66 / 0 |
| PI-RADS 5; MRI+PSAD+age | 89 / 66 | 10% | 0/89 | 0 / 0 | 66 / 0 |
| PI-RADS 5; MRI+PSAD+age | 89 / 66 | 15% | 0/89 | 0 / 0 | 66 / 0 |
| PI-RADS 5; MRI+PSAD+age | 89 / 66 | 20% | 0/89 | 0 / 0 | 66 / 0 |
| PI-RADS 5; 181-BM+MRI+PSAD+age | 89 / 66 | 5% | 0/89 | 0 / 0 | 66 / 0 |
| PI-RADS 5; 181-BM+MRI+PSAD+age | 89 / 66 | 10% | 0/89 | 0 / 0 | 66 / 0 |
| PI-RADS 5; 181-BM+MRI+PSAD+age | 89 / 66 | 15% | 0/89 | 0 / 0 | 66 / 0 |
| PI-RADS 5; 181-BM+MRI+PSAD+age | 89 / 66 | 20% | 1/89 | 0 / 1 | 66 / 0 |
| PI-RADS 5; 19-BM+MRI+PSAD+age | 89 / 66 | 5% | 0/89 | 0 / 0 | 66 / 0 |
| PI-RADS 5; 19-BM+MRI+PSAD+age | 89 / 66 | 10% | 0/89 | 0 / 0 | 66 / 0 |
| PI-RADS 5; 19-BM+MRI+PSAD+age | 89 / 66 | 15% | 1/89 | 0 / 1 | 66 / 0 |
| PI-RADS 5; 19-BM+MRI+PSAD+age | 89 / 66 | 20% | 4/89 | 1 / 3 | 66 / 0 |
| PI-RADS 5; 181-BM+19-BM+MRI+PSAD+age | 89 / 66 | 5% | 0/89 | 0 / 0 | 66 / 0 |
| PI-RADS 5; 181-BM+19-BM+MRI+PSAD+age | 89 / 66 | 10% | 1/89 | 0 / 1 | 66 / 0 |
| PI-RADS 5; 181-BM+19-BM+MRI+PSAD+age | 89 / 66 | 15% | 3/89 | 1 / 2 | 66 / 0 |
| PI-RADS 5; 181-BM+19-BM+MRI+PSAD+age | 89 / 66 | 20% | 6/89 | 1 / 5 | 66 / 0 |

Models were fitted once in the full FIS cohort and applied without subgroup refitting. Deferral means risk below the stated threshold. Deferral fractions use all patients in each stratum; missed csPCa fractions use all csPCa in that stratum. The total number of deferred biopsies equals the sum of benign cases, ISUP grade group 1 cancers and missed csPCa cases. These counts are apparent estimates. PI-RADS 1–3 includes 1–2 and 3; PI-RADS 4–5 includes 4 and 5.

**Supplementary Table S4. Cohort-specific validation of unchanged 181-BM at 0.007.**

| **Endpoint / cohort** | **n / events** | **AUC (95% CI)** | **Sensitivity** | **Specificity** | **PPV** | **NPV** | **TP/FP/TN/FN** |
| --- | --- | --- | --- | --- | --- | --- | --- |
| Any PCa; Retrospective | 101 / 73 | 0.82 (0.73–0.91) | 0.77 (0.65–0.86) | 0.71 (0.51–0.87) | 0.88 (0.77–0.94) | 0.54 (0.37–0.71) | 56/8/20/17 |
| Any PCa; Prospective | 161 / 140 | 0.75 (0.63–0.87) | 0.69 (0.61–0.77) | 0.67 (0.43–0.85) | 0.93 (0.87–0.97) | 0.25 (0.14–0.38) | 97/7/14/43 |
| csPCa; Retrospective | 101 / 60 | 0.77 (0.67–0.87) | 0.82 (0.70–0.90) | 0.63 (0.47–0.78) | 0.77 (0.64–0.86) | 0.70 (0.53–0.84) | 49/15/26/11 |
| csPCa; Prospective | 161 / 70 | 0.63 (0.55–0.72) | 0.74 (0.62–0.84) | 0.43 (0.33–0.54) | 0.50 (0.40–0.60) | 0.68 (0.55–0.80) | 52/52/39/18 |

AUC intervals use DeLong; operating-characteristic intervals are exact Clopper–Pearson 95% CIs.

***Supplementary Table S5.*** Stand-alone *urinary* biomarker discrimination *by MRI category* for both endpoints*.*

| **MRI stratum / endpoint** | **n / events** | **181-BM AUC (95% CI)** | **19-BM AUC (95% CI)** |
| --- | --- | --- | --- |
| PI-RADS 1–2; Any PCa | 21 / 10 | 0.72 (0.48–0.96) | 0.69 (0.45–0.93) |
| PI-RADS 1–2; csPCa | 21 / 4 | 0.43 (0.10–0.75) | 0.72 (0.38–1.00) |
| PI-RADS 1–3; Any PCa | 43 / 20 | 0.77 (0.62–0.92) | 0.68 (0.51–0.85) |
| PI-RADS 1–3; csPCa | 43 / 10 | 0.52 (0.33–0.71) | 0.77 (0.57–0.97) |
| PI-RADS 3; Any PCa | 22 / 10 | 0.80 (0.60–1.00) | 0.67 (0.39–0.95) |
| PI-RADS 3; csPCa | 22 / 6 | 0.58 (0.34–0.83) | 0.81 (0.53–1.00) |
| PI-RADS 4–5; Any PCa | 219 / 193 | 0.79 (0.69–0.88) | 0.66 (0.55–0.77) |
| PI-RADS 4–5; csPCa | 219 / 120 | 0.70 (0.63–0.77) | 0.81 (0.75–0.87) |
| PI-RADS 4; Any PCa | 130 / 105 | 0.79 (0.68–0.89) | 0.60 (0.48–0.73) |
| PI-RADS 4; csPCa | 130 / 54 | 0.74 (0.66–0.83) | 0.79 (0.72–0.87) |
| PI-RADS 5; Any PCa | 89 / 88 | 0.91 (CI not estimable) | 0.94 (CI not estimable) |
| PI-RADS 5; csPCa | 89 / 66 | 0.64 (0.50–0.79) | 0.83 (0.73–0.93) |

Raw biomarker scores were used. CIs are DeLong 95% intervals. PI-RADS 5 contains only one patient without PCa, so an any-PCa AUC CI is not reliably estimable. MRI groups are overlapping.

***Supplementary Table S6.***  *Centre-specific FIS cohort characteristics and diagnostic performance in the retrospective and prospective cohorts.*

| Characteristic / AUC (95% CI) | Córdoba | Seville |
| --- | --- | --- |
| Patients | 145 | 117 |
| Retrospective / prospective | 80 / 65 | 21 / 96 |
| Any PCa | 110 (75.9%) | 103 (88%) |
| csPCa | 92 (63.4%) | 38 (32.5%) |
| ISUP grade group 1 | 18 (12.4%) | 65 (55.6%) |
| No PCa | 35 (24.1%) | 14 (12%) |
| Any PCa: 181-BM | 0.79 (0.71–0.88) | 0.80 (0.68–0.91) |
| Any PCa: 19-BM | 0.73 (0.65–0.82) | 0.59 (0.42–0.76) |
| Any PCa: Locked 181-BM + 19-BM + PSA density + age | 0.89 (0.83–0.95) | 0.85 (0.76–0.94) |
| Any PCa: 181-BM + 19-BM + MRI + PSA density + age | 0.92 (0.88–0.97) | 0.95 (0.90–0.99) |
| csPCa: 181-BM | 0.72 (0.63–0.81) | 0.64 (0.54–0.74) |
| csPCa: 19-BM | 0.75 (0.67–0.83) | 0.80 (0.71–0.88) |
| csPCa: Locked 181-BM + 19-BM + PSA density + age | 0.89 (0.83–0.94) | 0.84 (0.76–0.92) |
| csPCa: 181-BM + 19-BM + MRI + PSA density + age | 0.92 (0.87–0.96) | 0.86 (0.79–0.93) |

Córdoba includes 80 retrospective-analysis and 65 prospective patients; Seville includes 21 and 96, respectively. Allocation uses site specific identifiers. AUCs have DeLong 95% CIs. Original locked equations and full-FIS MRI predictions were evaluated without centre-specific refitting.

**Supplementary Table S7. Likelihood-ratio comparisons of nested MRI-based models in the combined FIS cohort (n=262).**

| **Endpoint** | **Reduced model** | **Expanded model** | **LR statistic** | **df** | **P value** |
| --- | --- | --- | --- | --- | --- |
| Any PCa | MRI+PSAD+age | 181-BM+MRI+PSAD+age | 33.32 | 1 | <0.001 |
| Any PCa | MRI+PSAD+age | 19-BM+MRI+PSAD+age | 11.99 | 1 | <0.001 |
| Any PCa | MRI+PSAD+age | 181-BM+19-BM+MRI+PSAD+age | 44.76 | 2 | <0.001 |
| Any PCa | 19-BM+MRI+PSAD+age | 181-BM+19-BM+MRI+PSAD+age | 32.77 | 1 | <0.001 |
| Any PCa | 19-BM+MRI | 181-BM+19-BM+MRI | 36.85 | 1 | <0.001 |
| Any PCa | MRI+PSAD | 181-BM+19-BM+MRI+PSAD+age | 50.80 | 3 | <0.001 |
| csPCa | MRI+PSAD+age | 181-BM+MRI+PSAD+age | 20.39 | 1 | <0.001 |
| csPCa | MRI+PSAD+age | 19-BM+MRI+PSAD+age | 73.21 | 1 | <0.001 |
| csPCa | MRI+PSAD+age | 181-BM+19-BM+MRI+PSAD+age | 84.41 | 2 | <0.001 |
| csPCa | 19-BM+MRI+PSAD+age | 181-BM+19-BM+MRI+PSAD+age | 11.21 | 1 | <0.001 |
| csPCa | 19-BM+MRI | 181-BM+19-BM+MRI | 12.95 | 1 | <0.001 |
| csPCa | MRI+PSAD | 181-BM+19-BM+MRI+PSAD+age | 88.42 | 3 | <0.001 |

Separate logistic regression models were fitted for any PCa and csPCa. Likelihood-ratio (LR) tests compared each expanded model with its reduced model using the same patients. Degrees of freedom (df) indicate the number of additional model parameters. P values were not adjusted for multiple comparisons. These comparisons assess models fitted in FIS, not external validation of fixed published equations.

**Supplementary Table S8.** Diagnostic discrimination of locked dual-biomarker nomograms by PI-RADS category.

| **MRI stratum** | **n / csPCa** | **Any-PCa AUC (95% CI)** | **csPCa AUC (95% CI)** |
| --- | --- | --- | --- |
| PI-RADS 1–2 | 21 / 4 | 0.80 (0.60–1.00) | 0.74 (0.46–1.00) |
| PI-RADS 1–3 | 43 / 10 | 0.87 (0.76–0.98) | 0.81 (0.63–0.99) |
| PI-RADS 3 | 22 / 6 | 0.95 (0.87–1.00) | 0.82 (0.54–1.00) |
| PI-RADS 4–5 | 219 / 120 | 0.87 (0.81–0.93) | 0.84 (0.79–0.90) |
| PI-RADS 4 | 130 / 54 | 0.85 (0.77–0.93) | 0.85 (0.78–0.91) |
| PI-RADS 5 | 89 / 66 | 0.99 (CI not estimable) | 0.80 (0.68–0.92) |

The exact ONCOVER coefficients for 181-BM+19-BM+PSA density+age were applied unchanged. MRI was used only to stratify the evaluation and was not a predictor in either nomogram. Any-PCa and csPCa AUCs were calculated using their respective locked nomograms, with DeLong 95% confidence intervals. The n / csPCa column indicates the total number of patients and the number with csPCa, respectively. PI-RADS 5 included only one patient without PCa; therefore, an any-PCa DeLong confidence interval was not reliably estimable. MRI strata overlap, and small subgroup sizes and few events limit precision.

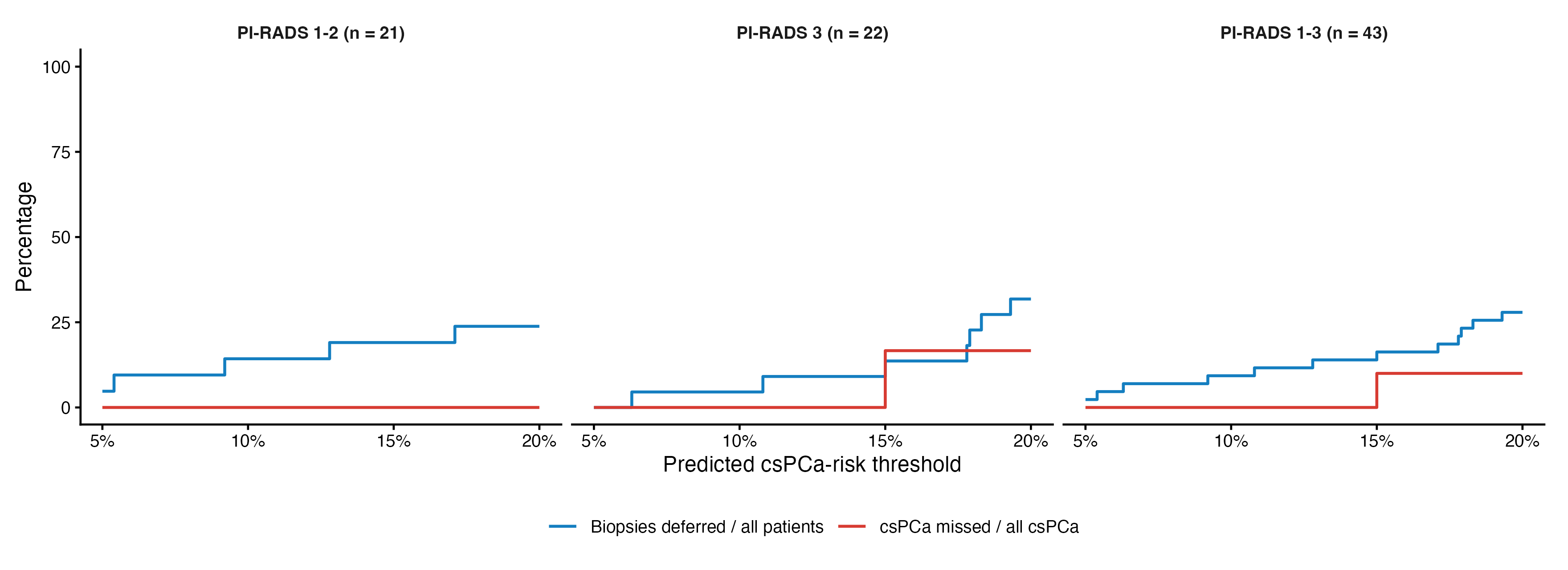

***Supplementary Figure S1.*** *Hypothetical biopsy deferral and missed* csPCa *across* 5%–20% *thresholds using the* intercept-recalibrated *dual-biomarker nomogram.* Blue: *deferred biopsies*/*all patients; red*: *missed csPCa*/all *csPCa. PI-RADS 1–2:* n=*21*, four *csPCa; PI-RADS 3:* n=*22*, six csPCa*; PI-RADS 1–3:* n=*43*, ten csPCa*. Groups overlap.* Intercept recalibration used all FIS patients, without subgroup refitting. These are apparent counts, *not* externally validated biopsy strategies*.*

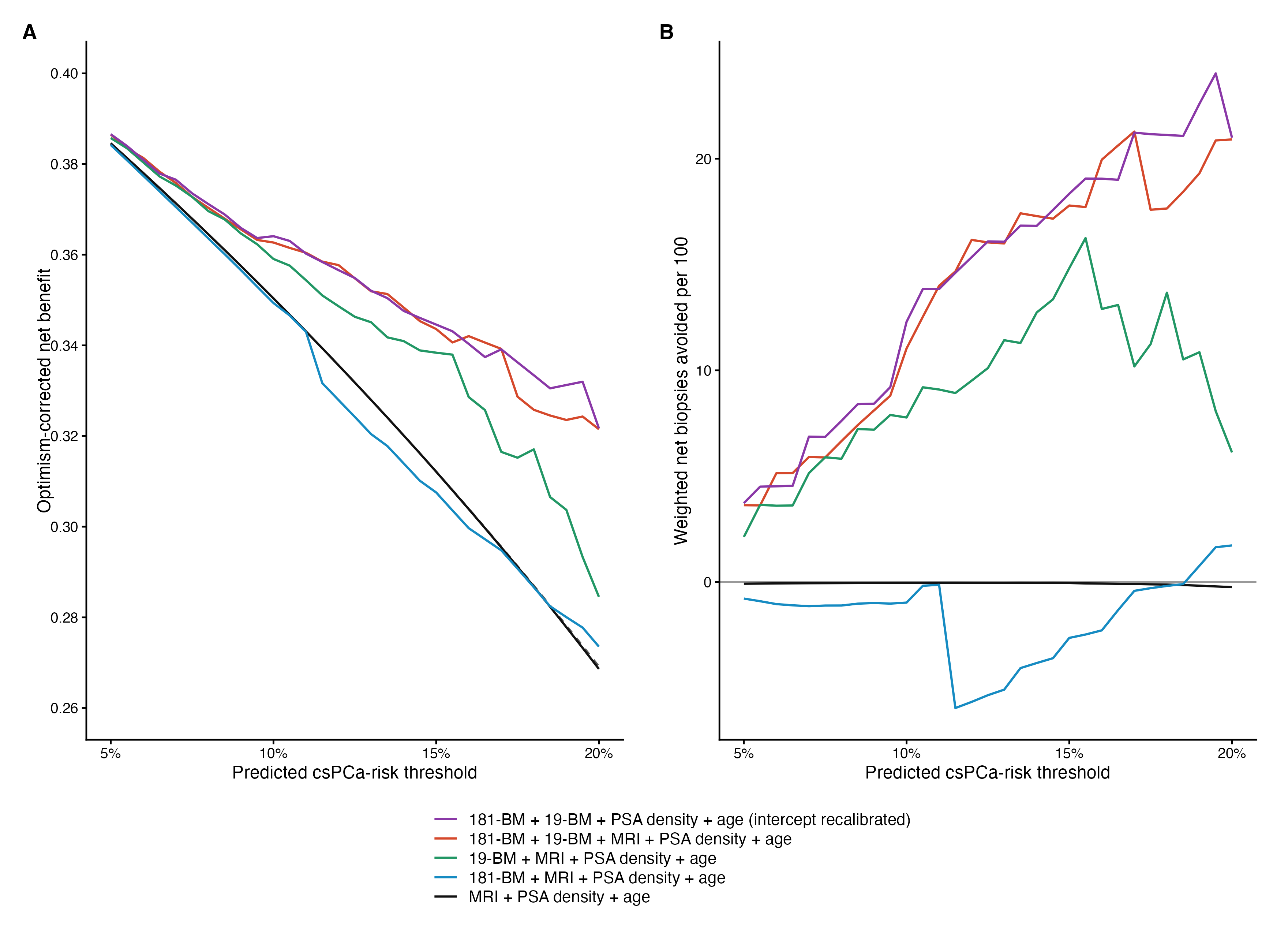

***Supplementary Figure S2.*** Bootstrap optimism-corrected clinical utility in PI-RADS 4 (n=130; 54 csPCa). A: net benefit; dashed line, biopsy-all; horizontal zero, biopsy-none. B: weighted net biopsies avoided per 100 relative to biopsy-all. Predictions derive from the full-FIS intercept-recalibrated nomogram or FIS-developed MRI models without subgroup refitting. Intercept recalibration and MRI-model fitting were repeated in bootstrap samples of the full FIS cohort, with performance optimism estimated within the PI-RADS 4 subgroup. The 5%–20% range is exploratory; weighted values are not integer deferrals.

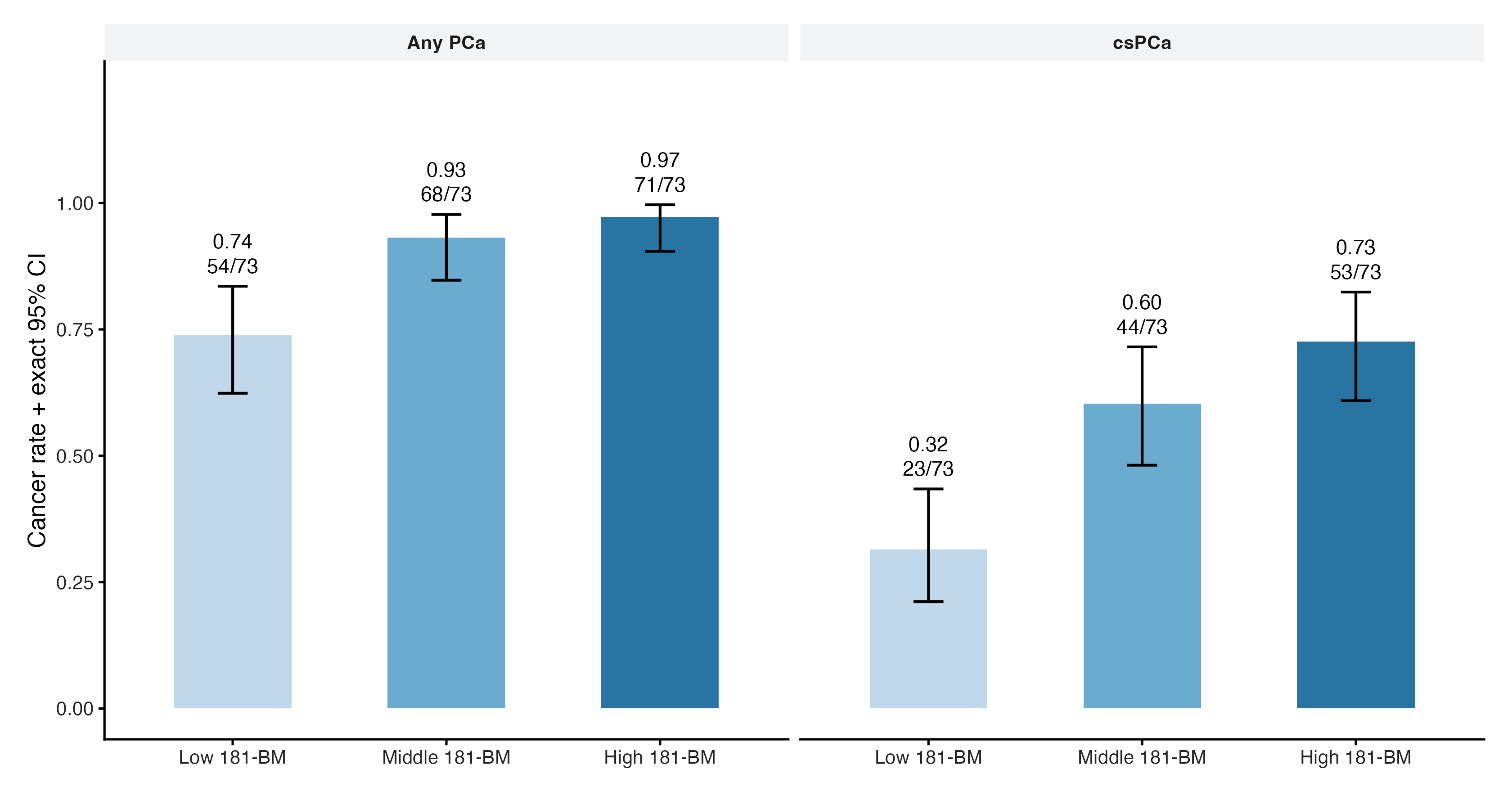

***Supplementary Figure S3.*** *Cancer rates across 181-BM tertiles in 219 patients with PI-RADS 4–5. Each tertile contained 73 patients. Any-PCa rates were 0.74, 0.93 and 0.97; csPCa rates were 0.32, 0.60 and 0.73 (both trend P < 0.001). Column heights show the observed cancer proportions; vertical error bars show exact Clopper–Pearson 95% CIs. Labels show the proportion and events/patients.*

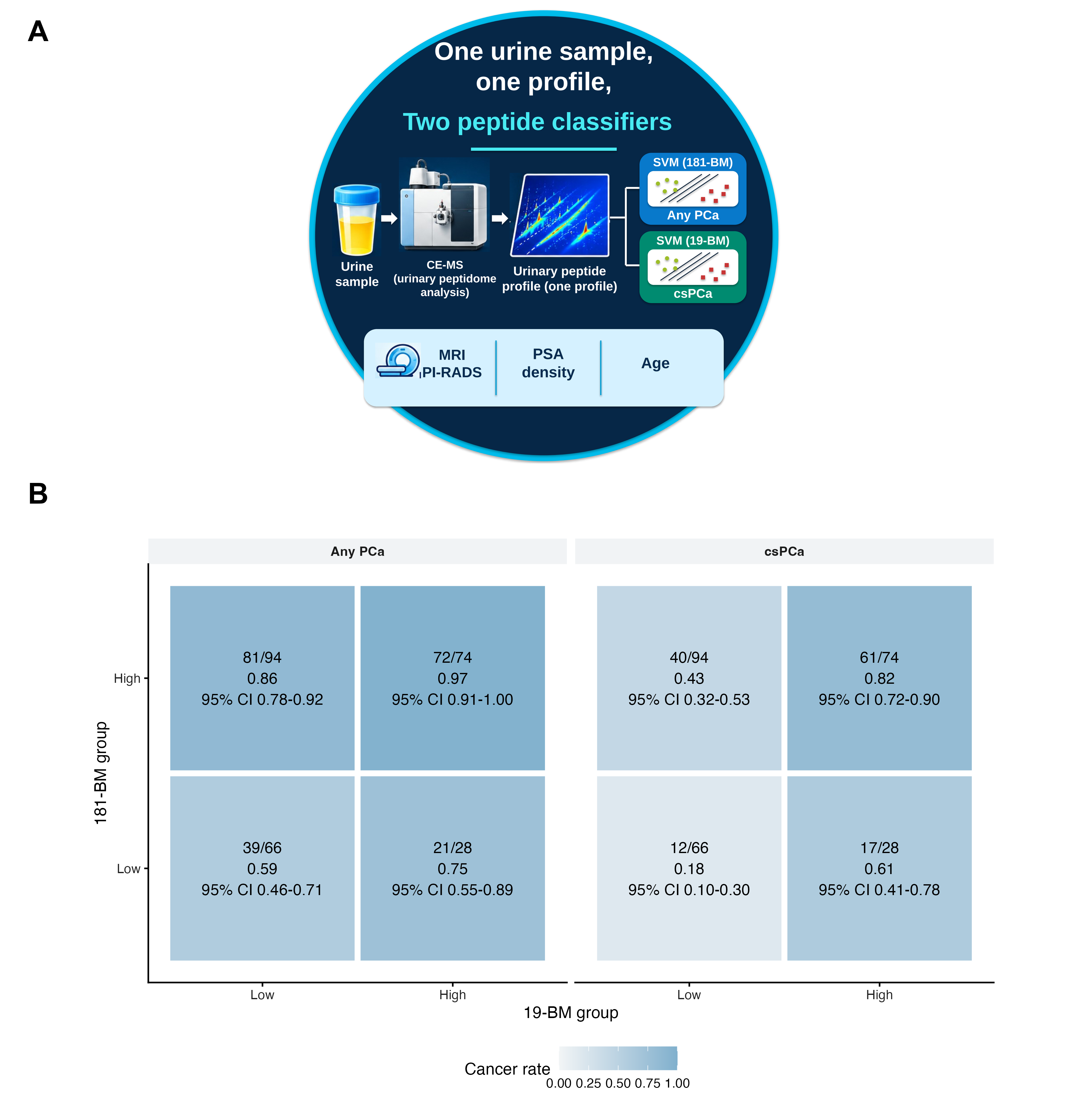

***Supplementary Figure* S4*.*** *A: One urine sample yields one CE-MS profile for two peptide classifiers: 181-BM for any PCa and 19-BM for csPCa. PSA density and age are clinical predictors in the nomograms; PI-RADS is used in the MRI models. B: Complementarity* at *the published 181-BM cutoff of 0.007 and 19-BM cutoff of −0.07. High means at or above the* score *cutoff. Each cell shows events/patients, the proportion and exact* binomial *95% CI*, separately for any *PCa and csPCa*. These *are* biomarker-score cutoffs, not predicted-probability thresholds. A double-low result *does not exclude csPCa. The same 262 patients contribute to both outcome matrices in B.*
