## Supplementary material for "Urinary proteomics in the MRI era: External validation of CE-MS-derived biomarkers and risk nomograms for prostate cancer diagnosis": Take-Home Message

Locked urinary dual-biomarker nomograms demonstrated robust diagnostic discrimination in a contemporary MRI-selected population. Intercept recalibration and MRI integration improved risk estimation. Combining urinary biomarkers with MRI may refine prostate cancer detection and inform personalised biopsy decisions, pending independent external validation.
